# Infant nirsevimab coverage, RSV-B escape, and real-world effectiveness: a global genomic and biophysical modelling study

**DOI:** 10.64898/2026.12.25.26371490

**Authors:** Kathy Leung, Tommy Tsan-Yuk Lam, Joseph T. Wu

## Abstract

**Background:** Prefusion F (pre-F) RSV interventions (infant nirsevimab and maternal or older-adult vaccines) rolled out asymmetrically during 2023–2026. Whether predicted RSV-B escape is enriched among sequenced cases in higher-coverage settings, and how this relates to age, effectiveness, and F–G diversity, remain unquantified.

**Methods:** We analysed 61,089 non-embargoed RSV F genomes (49,102 paired F+G; 2000–2026; excluding 398 active-embargo records ≥ 1 January 2027), calibrated a bivalent-IgG model for nirsevimab and clesrovimab, compiled 31-country coverage, 26 effectiveness estimates, and GISAID ages (n = 5,641 RSV-B), and evaluated 2025–2026 risk models.

**Findings:** Across 16,546 viable post-2023 RSV-B genomes, all 28 cases meeting the predicted extreme nirsevimab threshold (IgG IC50 ≥ 50×) came from rollout countries versus 0/6,802 elsewhere (*p* < 0.01), with higher odds at higher coverage (adjusted OR 1.48/+10%, *p* < 0.01, country-jackknife Firth OR 1.43 [95% CI 0.96–2.14]; ≥ 10× OR 1.25 [1.08–1.43]). All 15/28 extreme cases with recorded age were < 2 years; at ≥ 10×, rollout proportions were 22/1,328 (1.66%) in < 2 years vs 1/2,102 (0.05%) in ≥ 2 years (OR 35.4, *p* < 0.01; interaction *p* < 0.01; non-rollout OR 1.01). None met ≥ 5× in viable RSV-A or ≥ 10× in Abrysvo-only UK/Argentina seasons (0/1,943); clesrovimab buffered nearly all 1-nt Site IV hits. Breakthrough-enrichment modelling illustrated compatibility between preserved effectiveness (mean 81.2% mAb) and French breakthrough resistance (∼12.5%; 6.8% from 1.08% input). Inter-continental G dissimilarity exceeded 0.90; Hong Kong and Chinese mainland had 0/387 ≥ 5×. Held-out 2025–2026 AUROCs were 0.975–0.977 (Site Ø ranking), 0.915 vs 0.675 (age-weighted exposure; n = 5), and 0.663–0.682 (F + G Ridge).

**Interpretation:** Predicted extreme RSV-B escape occurred solely in rollout countries and, where age was recorded, in children < 2 years. Without prophylaxis or sampling-strategy metadata, public genomes cannot separate breakthrough-hospitalisation enrichment from within-host selection, supporting age- and programme-stratified surveillance.

**Funding:** General Research Fund.

**Research in context:** *Evidence before this study:* We searched PubMed, bioRxiv and medRxiv through 20 December 2026 using combinations of “respiratory syncytial virus”, “nirsevimab”, “clesrovimab”, “prefusion F vaccine”, “resistance”, “deep mutational scanning”, “effectiveness”, and “evolutionary forecasting”. Pre-rollout surveillance ^1^ and trials ^2^ confirmed broad conservation of the nirsevimab Site Ø epitope while noting sporadic RSV-B resistance-associated substitutions (I64T, K68E, N208S, N201T). Following widespread deployment in 2023–2025, French surveillance (POLYRES and POLYRES-2 studies ^3,4^) detected Site Ø resistance mutations in 12.5% of RSV-B breakthroughs versus < 1% in RSV-A, while Spanish national surveillance documented broad first-season antigenic conservation followed by sporadic RSV-B F:N201T breakthroughs across distinct genetic backgrounds in 2025–2026 ^5,6^; nevertheless, observational studies and systematic meta-analyses consistently reported 70–85% hospitalisation effectiveness across mAbs and vaccines ^7,8^. Simonich et al. mapped RSV F mutational constraints via deep mutational scanning and proposed a bivalent-IgG avidity model explaining subtype-B vulnerability *in vitro* ^9^, while US genomic surveillance ^10^ and AReSVi-006 trial analyses ^11^ found no escape from older-adult pre-F vaccines. However, no global analysis had unified 2000–2026 F and G genomics with quantitative coverage, host-age stratification, clinical effectiveness data, and escape-risk evaluation.

*Added value of this study:* Uniting 61,089 non-embargoed RSV F genomes (49,102 paired F + G) with calibrated biophysical modelling, 31-country coverage records, GISAID patient-age metadata, and 26 real-world effectiveness estimates, we link higher infant-nirsevimab coverage to higher predicted RSV-B escape among sequenced cases, alongside a 2 × 2 age-stratified surveillance comparison showing 35-fold enrichment at ≥ 10× in children < 2 years inside rollout countries (all 15 known-age ≥ 50× cases < 2 years) and none detected in UK or Argentine Abrysvo-only cohorts. Our breakthrough-enrichment model illustrates how ∼1% surveillance prevalence can coexist with ∼84% effectiveness and elevated resistance among hospitalised breakthroughs, while paired F + G analyses reveal high inter-continental G dissimilarity (> 0.90) uncoupled from Western mAb rollout and inform exploratory 2026–2027 surveillance watchlists.

*Implications of all the available evidence:* Published studies indicate that infant nirsevimab, maternal Abrysvo, and older-adult pre-F vaccines remain effective across circulating lineages including B.D.E.1. Because public surveillance metadata cannot separate preferential sampling of hospitalised paediatric breakthroughs from within-host selection or community spread, surveillance programmes should record sampling strategy, patient age, and prophylaxis history together, monitor individuals aged ≥ 2 years alongside B.D.E.1 + R209Q lineages, and consider complementary Site IV mAb or polyclonal vaccine options.

## Introduction

Between 2023 and 2026, prevention of respiratory syncytial virus (RSV), a leading cause of severe lower respiratory tract infection in young children and older adults globally and across Asia ^12−14^, was transformed by prefusion-stabilised fusion (pre-F) glycoprotein interventions across three target groups: long-acting infant monoclonal antibodies (mAbs) targeting Site Ø (nirsevimab) or Site IV (clesrovimab), maternal bivalent pre-F vaccination (Abrysvo), and older-adult pre-F vaccines (Arexvy, Abrysvo, and mRNA-1345) ^15−20^. Global uptake has been sharply asymmetric: France, Spain, Chile, Ireland and the US rapidly reached 45–94% seasonal infant nirsevimab coverage, the UK and Argentina rolled out high-uptake maternal or older-adult vaccination without universal infant mAbs, and most of Asia (including Hong Kong SAR and Chinese mainland) maintained minimal universal mAb uptake through 2026 ^21,22^.

Although the RSV F glycoprotein evolves far more slowly than the hypervariable attachment glycoprotein (G) ^1,23^, single-epitope mAb prophylaxis carries inherent escape vulnerability, illustrated by the Phase 3 failure of suptavumab after RSV-B L172Q/S173L swept globally ^24^ and sporadic Site Ø resistance-associated substitutions (RASs; I64T, K68E, N208S, and N201T) in nirsevimab trials ^1,2^. Two recent advances sharpened this concern yet left an unexplained gap between bench and clinic. Using pseudovirus deep mutational scanning (DMS), Simonich et al showed in vitro that bivalent IgG avidity buffers Site Ø mutations in RSV-A but leaves RSV-B acutely vulnerable due to approximately 100-fold weaker baseline monomeric Fab affinity ^9^. Clinically, French nationwide surveillance (POLYRES and POLYRES-2 studies) found Site Ø RASs in 12.5% of RSV-B nirsevimab breakthroughs versus < 1% in RSV-A, concentrated within 90 days post-dose as antibody titres waned ^3,4^, yet observational studies and systematic meta-analyses consistently reported 70–85% population-level hospitalisation effectiveness ^7,8,25^.

Three questions remain unresolved globally. First, is predicted reduced susceptibility to nirsevimab more frequent among sequenced RSV-B cases in higher-coverage settings and children < 2 years, and how does this compare with polyclonal vaccination? Second, how do F and G co-evolve across high-rollout Western settings versus low-rollout Asia? Third, how well can biophysical avidity, DMS fitness, codon constraints, G divergence, and age-stratified coverage prioritise emerging mutations, evaluate clade trends, and illustrate effectiveness impacts? We address these across 61,089 RSV F genomes (49,102 paired F + G; 2000–2026), 31-country coverage, GISAID ages, and 26 effectiveness estimates.

## Methods

### Study design and sequence curation

We retrieved all publicly available 2000–2026 RSV-A and RSV-B genomes from Pathoplexus/INSDC ^26^ (n = 69,186) and GISAID EpiRSV (n = 45,298) on 18 December 2026. Cross-checking Publishing Embargo until fields across patient-status and dates/location exports, we excluded all 398 raw records carrying active embargoes (1 January 2027 or later; 284 RSV-A, 114 RSV-B), retaining 44,900 non-embargoed GISAID records; excluding all 1,658 records with any historical embargo tag yielded identical inferences (Supplementary Information, Table S1). Sequences were aligned and translated for F and G proteins using Nextclade v3.30.0 ^27^. Quality control required human or unspecified host, 2000–2026 collection year, full-length F protein (574–575 amino acids), zero frameshifts or internal stops within the 504-residue ectodomain (residues 26–529), and ≥ 90% unambiguous amino acid coverage across the ectodomain. Two-stage cross-database deduplication removed 18,037 overlapping records (matching identical whole-genome nucleotide substitution profile, collection date, and country; or matching standardised strain identifier and collection year), yielding 61,089 unique F genomes (31,030 RSV-A, 30,059 RSV-B; 26,396 unique non-embargoed GISAID EPI_ISL accessions), of which 49,102 (25,213 RSV-A, 23,889 RSV-B) had paired full-length G translations (**Supplementary Information**).

### Phenotypic scoring and biophysical avidity modelling

Each F ectodomain sequence was scored using the deep mutational scanning maps of Simonich et al ^9^ for seven monoclonal antibodies (in monomeric Fab and bivalent IgG formats), pooled polyclonal human sera (average across 12 adult serum samples), and viral cell-entry function. Cumulative mutation scores were calculated relative to both the 2018–2022 subtype consensus sequence and the RSV-A Long reference strain; sequences were classified as functionally viable if every constituent F substitution retained a cell-entry score of ≥ −1.5 ^9^. Because bivalent IgG avidity buffers weak-to-moderate reductions in monomeric binding affinity, we mapped cumulative Fab escape scores to predicted bivalent IgG neutralisation (IC50) fold-changes using the equilibrium mass-action avidity and ligand-depletion model described by Simonich et al ^9^ and Jarmoskaite et al ^28^. Model parameters were calibrated against experimental assay pairs with quantifiable IC50 values for nirsevimab (n = 37) and clesrovimab (n = 13); full equations and parameter estimates are provided in **Supplementary Information (Table S2)**. Thresholds for moderate-to-high escape (predicted IgG IC50 fold-change ≥ 10×), extreme escape (≥ 50×), and a lower sensitivity threshold (≥ 5×) were prespecified.

### Immunisation coverage, host-age stratification, and clinical effectiveness

Countries were grouped into four 2023–2026 tiers: Tier 1 (T1) early universal or high-uptake infant nirsevimab (13 countries), Tier 2 (T2) high-income vaccine or delayed-mAb comparators (eight countries), Tier 3 (T3) low-rollout Asia, and Tier 4 (T4) minimal-rollout Africa and Latin America (excluding Chile). Genomes were linked to hemisphere-aware 2021–2026 coverage across 31 countries (30 post-2023; 88.1% of post-2023 viable RSV-B; **Tables S3a–b**). GISAID metadata yielded 5,641 post-2023 viable RSV-B genomes classified as < 2 versus ≥ 2 years and 3,003 T1 numeric-age genomes for a 2 × 2 age-stratified surveillance comparison (**Tables S4a–b**); we also audited GISAID sampling strategy across all 16,546 post-2023 viable RSV-B genomes (**Supplementary Information**). Twenty-six 2023–2026 hospitalisation effectiveness estimates (10 countries; **Table S5**) were matched to country–season genomics and illustrated with a breakthrough-enrichment model (85% susceptible effectiveness; **Supplementary Information**).

### F–G co-evolution, escape-risk evaluation, and scenario modelling

Across 49,102 paired genomes, we quantified G-protein amino acid divergence, putative N-linked glycosylation motifs, co-occurrence (linkage disequilibrium, *r*^2^) between F and G substitutions, and six-continent 2023–2026 Bray–Curtis dissimilarity (**Supplementary Information**). To prevent temporal data leakage, all consensus codons, feature scalings, and regression weights were estimated strictly on sequences collected up to 2024 and evaluated on held-out 2025–2026 sequences across three exploratory modules, before refitting on 2000–2026 data for 2026–2027 watchlists and illustrative 2026–2028 conditional scenarios (full equations and parameters in **Supplementary Information, Tables S6–S9**). Module 1 compared nested regularised (Ridge) regression models (including 4-year time-decayed 2000–2024 and recent 2019–2024 windows) against frequency-damped multinomial replicator models ^29^.

Module 2 evaluated regularised logistic regression across ∼9,300 whole-F mutations and a fixed codon-aware mechanistic index combining single-nucleotide accessibility, transition bias, predicted IgG neutralisation fold-change, and cell-entry fitness across RSV-B Site Ø (B.D.E.1 S211N and R209Q backbones) and Site IV clesrovimab candidates. Module 3 evaluated country-coverage binomial logistic models (11,703 training, 7,058 held-out) and tested adding effective host exposure (coverage restricted to children < 2 years) on the known-age cohort (3,696 training, 2,362 held-out), alongside conditional 2026–2028 replicator scenarios (2026 baselines: 0.50% T1; 0.05% Hong Kong).

### Statistical analysis

Rollout-tier and 2 × 2 age contrasts used two-sided Fisher’s exact tests and 95% Wilson CIs. Binomial logistic models (post-2023 n = 14,577; 2021–2026 n = 18,761) reported odds ratios (ORs) per +10 percentage-point coverage increase and asymptotic 1-df LRT p-values, univariately and adjusted for maternal Abrysvo; country-level sensitivity used Firth logistic regression with delete-one-country jackknife 95% CIs (30 countries) and leave-one-event-country-out refits, and a Tier 1 × age (< 2 years) interaction test assessed rollout-by-age modification at ≥ 10×. Descriptive effectiveness correlations used Pearson r with exact two-sided t-tests; 26-year replicator attribution reported standardised weights and nominal drop-one deviance changes (ΔD) without parametric p-values. All analyses were run in pure base MATLAB (R2026b; **Supplementary Information**).

## Results

Quality filtering, active-embargo exclusion (398 raw GISAID records), and deduplication (18,037 duplicates removed) of 114,484 raw sequences yielded 61,089 unique, non-embargoed RSV F genomes spanning 2000–2026 (31,030 RSV-A and 30,059 RSV-B; **Table S1**). In-sample calibration of the equilibrium bivalent-IgG model against quantifiable Simonich et al assays (**Table S2; Figure S2**) reproduced measured IgG IC50 values for nirsevimab (n = 37 pairs; *r* = 0.750, RMSE 0.539 log_10_ units) showed a 97-fold wild-type monomeric affinity asymmetry between RSV-A (*K*_D,A_ = 0.0283 nM) and RSV-B (*K*_D,B_ = 2.747 nM), whereas clesrovimab (n = 13 pairs; *r* = 0.954, RMSE 0.261 log_10_ units) exhibited ultra-high affinity for both subtypes (*K*_D, A_ = 0.0383 nM; *K*_D,B_ = 0.0464 nM).

Biophysical scoring confirmed stark subtype asymmetry (**Figure 1; Figure S1**). Zero viable RSV-A genomes across 2000–2026 (0/30,565; 0/15,988 post-2023; one non-viable 2025 genome reached 7.3×) reached predicted nirsevimab IgG fold-change ≥ 5×, as bivalent buffering compressed 10- to 70-fold Fab hits (N67T, K209E, K201E) to 1.0–1.1×. Conversely, RSV-B sits near the avidity buffering boundary: after transient pre-rollout fluctuations (2002, n = 21, 4.76%; 2014–2015, 2.54% ≥ 5×, 0% ≥ 50×), post-2023 RSV-B showed sustained escape increases (≥ 5×: 0.24% in 2023 to 0.60–0.66% in 2024–2026; ≥ 50×: 0.05% to 0.13–0.26%; **Figure 1**). On the dominant B.D.E.1 (S190N + S211N + S389P) backbone, Site Ø substitutions drove 50–1,559× predicted IgG loss, led by N208D/Y/T/I + S211N (n = 20), K68I + S211N (n = 3), and I64T + R209Q or N201T combinations (n = 5; **Figure 1; Table S4**). Across 16,546 viable post-2023 RSV-B genomes, all 28 predicted extreme-escape cases (≥ 50×) were sampled in T1 rollout countries (France 10, USA 7, Spain 7, Chile 3, Ireland 1) versus 0/6,802 elsewhere (**Figure 1**), and remained enriched versus T2 comparators (≥ 10×: 44/9,744 [0.45%] vs 2/3,836 [0.05%], OR 8.70, *p* < 0.01; ≥ 50×: 28 vs 0, *p* < 0.01). By contrast, none reached predicted ≥ 5× clesrovimab escape post-2023 in either subtype; bivalent avidity buffered nearly all 1-nt Site IV hits (K470E, N426D, K445M/N/Q/I, R429S) to 1.0–1.3×, with only S443P reaching 3.1× (RSV-A, n = 7 pre-2025) and 5.1× (RSV-B, n = 0; **Table S8**).

**Figure 1:**
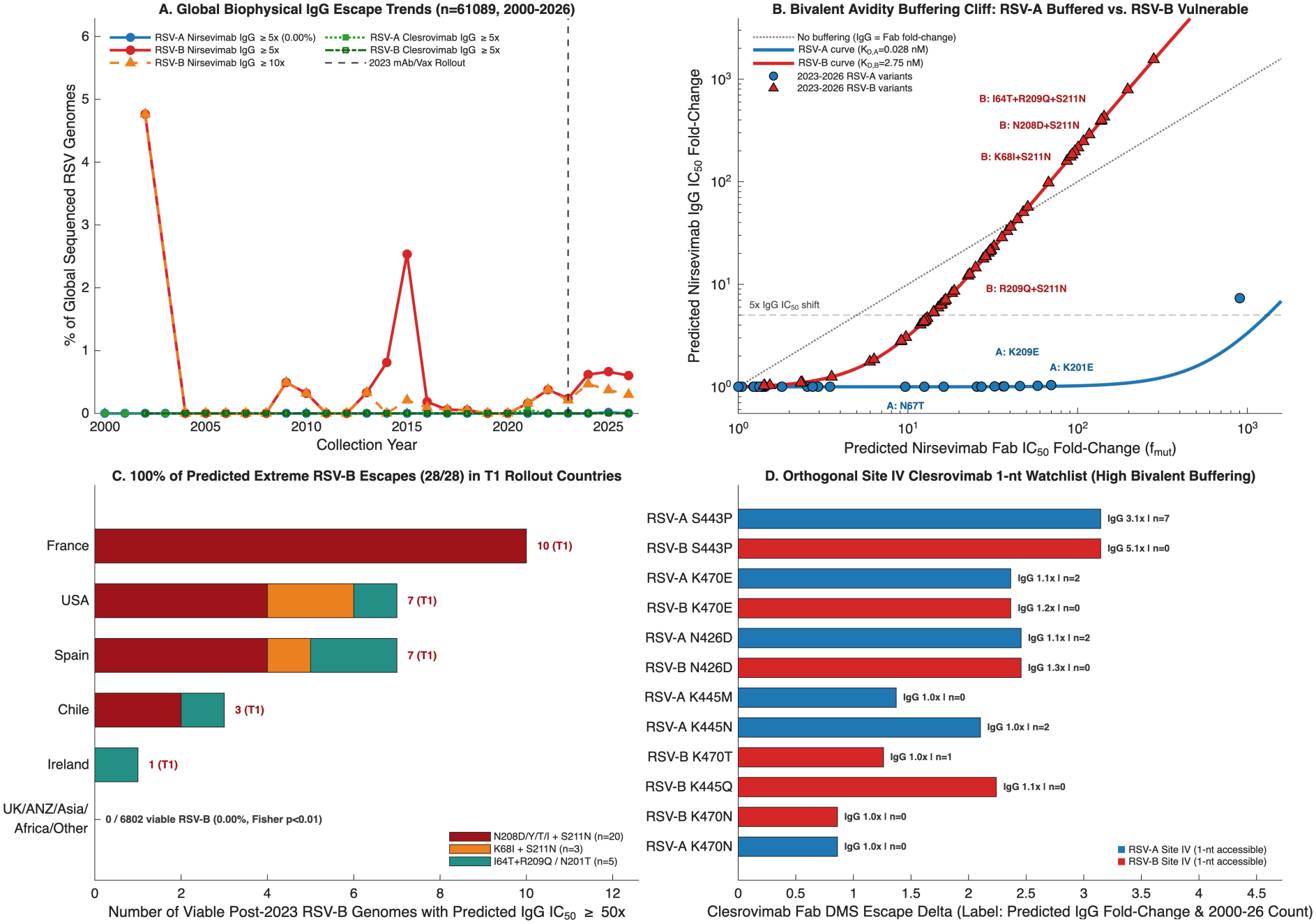
Global RSV F escape landscape, biophysical avidity asymmetry, and dual-mAb contrast (2000–2026). (A) Annual percentage of globally sequenced, quality-controlled, non-embargoed RSV-A and RSV-B genomes (n = 61,089; 2000–2026) exceeding predicted bivalent-IgG IC_50_ fold-change thresholds for nirsevimab (≥ 5× and ≥ 10×) and clesrovimab (≥ 5×); dashed vertical line marks the 2023 rollout onset. Viable RSV-A remains 0.00% across all years, whereas RSV-B exhibits a sustained post-2023 rise following sporadic pre-rollout Site Ø fluctuations (2002, n = 21; transient 2015 wave). (B) Calibrated equilibrium mass-action bivalent-IgG avidity buffering curves mapping predicted monovalent Fab IC_50_ fold-change (*f*_mut_) to bivalent IgG fold-change for RSV-A (blue, *K*_D,A_ = 0.028 nM) versus RSV-B (red, *K*_D,B_ = 2.75 nM), overlaid with unique circulating 2023–2026 Site Ø amino acid variants (blue circles, RSV-A; red triangles, RSV-B), calibrated in-sample against Simonich et al. experimental assay pairs (nirsevimab *r* = 0.75, clesrovimab *r* = 0.95). (C) Geographic distribution and mutation composition of all 28 viable post-2023 RSV-B genomes meeting the predicted extreme nirsevimab-escape threshold (≥ 50×), with 100% (28/28) in Tier 1 (T1) universal infant-nirsevimab countries (France 10, USA 7, Spain 7, Chile 3, and Ireland 1) versus 0/6,802 elsewhere (Fisher *p* < 0.01). (D) Orthogonal Site IV clesrovimab 1-nt accessible watchlist across RSV-A (blue) and RSV-B (red), plotting DMS Fab escape delta (bars) with predicted bivalent IgG fold-change and 2000–2026 global counts (labels), confirming strong buffering (1.0–1.3×) with the 1-nt transition S443P (3.1× RSV-A, 5.1× RSV-B) as the sole modest threat.

Linking viable RSV-B genomes to 31-country coverage (post-2023 n = 14,577 across 30 countries; 2021–2026 n = 18,761; **Tables S3a–b**) showed higher predicted escape in higher infant-nirsevimab coverage settings, absent under maternal vaccination (**Figure 2; Figure S3**). Post-2023 escape (≥ 10× / ≥ 50×) increased from 0.06% (3/4,705) / 0.00% at 0% coverage to 0.29% / 0.12% at 1–50% and 0.78% / 0.50% at 51–85%, with a similar level above 85% (0.58% / 0.48%) while human-sera escape stayed flat (+0.315–0.319). In post-2023 binomial logistic models, each +10 percentage-point rise in infant nirsevimab raised ≥ 50× escape odds 1.41-fold (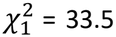, *p* < 0.01; 2021–2026 OR 1.46, *p* < 0.01; **Figure 2**). Adjusting jointly for maternal Abrysvo in genome-level models, infant nirsevimab remained associated with ≥ 50× (OR 1.48, *p* < 0.01) and ≥ 10× escape (adjusted OR 1.25, *p* < 0.01), whereas maternal Abrysvo showed no clear association (OR 1.15, *p* = 0.522 for ≥ 50×; OR 1.03, *p* = 0.767 for ≥ 10×), with none ≥ 10× in the UK (0/2,473 post-2023; 0/1,823 in active 2024–2026 Abrysvo seasons) or Argentina (0/120 in 2024). In country-level Firth sensitivity analyses across 30 countries (**Supplementary Information**), adjusted OR per +10% was 1.25 (country-jackknife 95% CI 1.08–1.43) for ≥ 10× and 1.43 (95% CI 0.96–2.14; univariate 1.40, 1.02–1.91; leave-one-event-country-out range 1.39–1.74) for ≥ 50×, reflecting that only five countries contributed ≥ 50× events.

**Figure 2:**
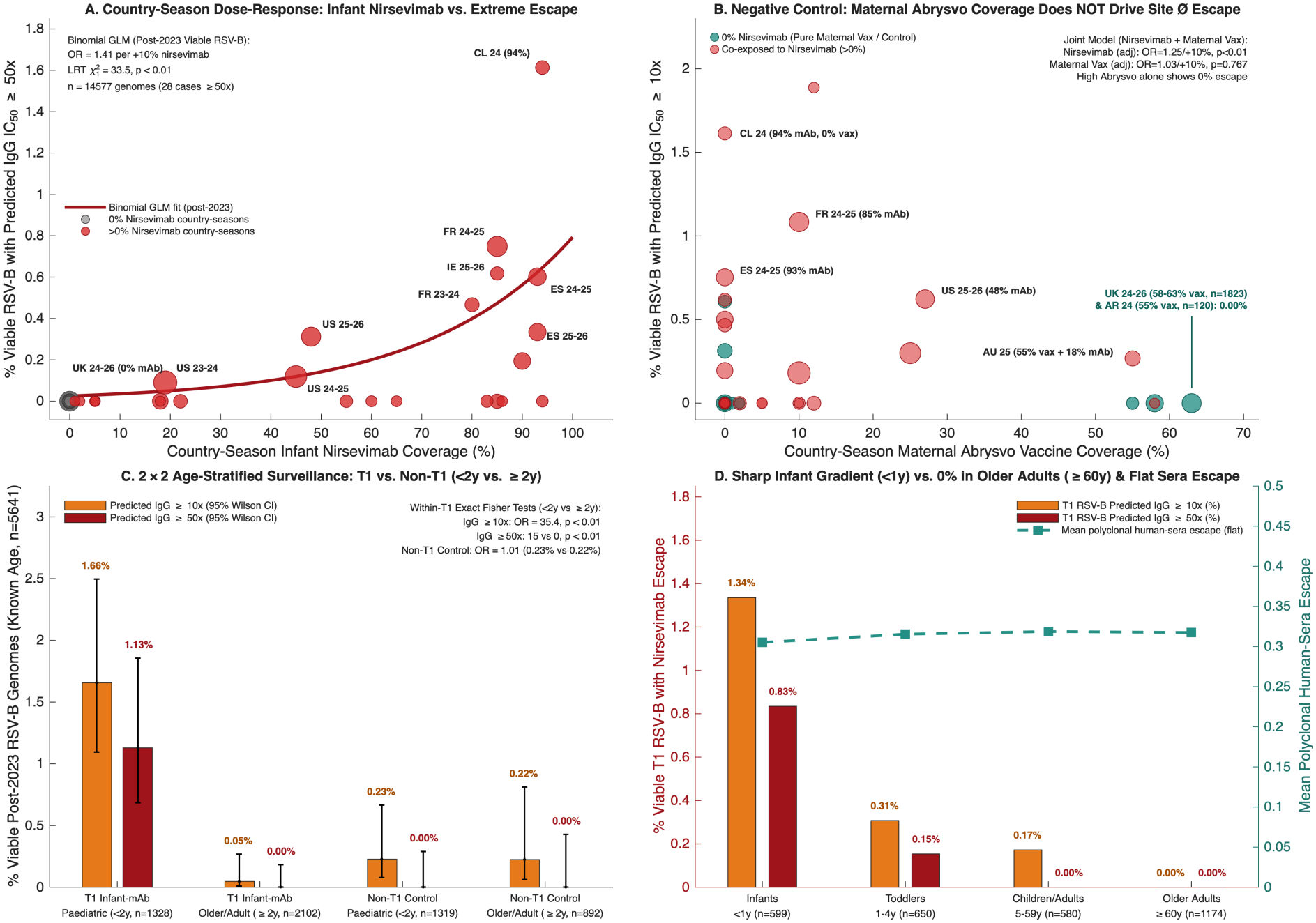
Infant nirsevimab coverage association and age-stratified surveillance comparison in RSV-B (2023–2026). (A) Hemisphere-aware country–season infant nirsevimab coverage (%) versus percentage of viable post-2023 RSV-B genomes with extreme IgG escape (≥ 50×) across 30 post-2023 countries (n = 14,577; 28 cases); bubble area scales with sample size and the curve shows the genome-level binomial GLM (OR 1.41 per +10%, 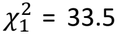, *p* < 0.01; country-jackknife Firth sensitivity in Supplementary Information). (B) Negative-control comparison of maternal Abrysvo coverage (%) versus viable RSV-B escape (≥ 10×), distinguishing 0%-nirsevimab settings (teal; UK 2024–26 n = 1,823 and Argentina 2024 n = 120: 0.00%) from nirsevimab-co-exposed settings (coral); inset reports joint multivariable GLM estimates (nirsevimab adjusted OR 1.25/+10%, *p* < 0.01; maternal Abrysvo OR 1.03/+10%, *p* = 0.767). (C) 2 × 2 age-stratified surveillance comparison crossing rollout tier (T1 vs non-T1) by GISAID patient age (< 2y vs ≥ 2y, n = 5,641 viable post-2023 RSV-B), showing ≥ 10× (orange) and ≥ 50× (dark red) percentages with 95% Wilson CIs (T1 < 2y vs ≥ 2y: 1.66% vs 0.05%, OR 35.4, *p* < 0.01; ≥ 50×: 15 vs 0, *p* < 0.01; non-T1 OR 1.01; Tier 1 × age interaction at ≥ 10×, *p* < 0.01). (D) Fine-grained four-bracket numeric age gradient inside T1 countries (n = 3,003), showing monotonic decline to 0/1,174 (0.00%) in older adults ≥ 60y (bars, left axis) against flat background polyclonal human-sera escape (+0.305–0.319, dashed teal line, right axis). Panel D excludes 427 French categorical “<2” records (including nine of 15 known-age ≥ 50× cases); all 28 ≥ 50× cases lacked recorded sampling strategy (**Supplementary Information**).

GISAID age metadata (n = 5,641 post-2023 viable RSV-B) showed strong paediatric concentration inside rollout countries (**Figure 2; Table S4**). Within T1, predicted escape was 35.4-fold higher in children < 2 years (22/1,328 [1.66%] ≥ 10×; 15/1,328 [1.13%] ≥ 50×) versus ≥ 2 years (1/2,102 [0.05%] and 0/2,102 [0.00%]; both Fisher *p* < 0.01), whereas non-T1 controls showed an exact null (3/1,319 [0.23%] vs 2/892 [0.22%]; OR 1.01, *p* = 1.00; zero ≥ 50× cases), yielding a significant Tier 1 × age (< 2 years) interaction at ≥ 10× (ROR 34.9, interaction LRT *p* < 0.01; Firth 25.5). All 15 known-age ≥ 50× cases were < 2 years (age missing for 13/28); nine were French categorical “<2” submissions (December 2024–January 2025) omitted from the numeric-age panel (n = 3,003; six ≥ 50× cases), which declined from < 1 year (1.34% / 0.83%) to 1–4 years (0.31% / 0.15%), 5–59 years (0.17% / 0.00%), and 0/1,174 (0.00%, 95% CI 0.00–0.33%) in ≥ 60 years despite flat human-sera escape (+0.305–0.319). All 28 ≥ 50× cases had unrecorded GISAID sampling strategy (explicit baseline/sentinel submissions: 0/239 in T1, 0/651 elsewhere).

Across 26 hospitalisation effectiveness estimates from 10 countries sharing 15 country–season genomic backgrounds (**Figure 3, Table S5**), published effectiveness remained high across all modalities. Descriptive correlations across 15 infant nirsevimab estimates (mean 81.2%, range 65.0–94.6%) could not resolve an association with RSV-B ≥ 10× escape (*r* = −0.39, *p* = 0.15) or circulating RSV-B share (*r* = +0.12, *p* = 0.66), (France 2024–25 OVNI 84.9%, 95% CI 80.0–88.6%). Maternal Abrysvo (six estimates, four backgrounds; mean 75.8%, range 67.6–83.9%) showed no clear trend with human-sera escape (*r* = +0.13, *p* = 0.81) or circulating RSV-B share (*r* = +0.09, *p* = 0.87), (UK/Argentina 71.3–83.9% under 87.0–94.8% B.D.E.1). Older-adult vaccines (five estimates, three backgrounds; first-season mean VE 79.1%, UKHSA HARISS 82.3%) had lower US two-season cumulative VE (58.0–61.0%, paired to 2024–25 genomics; human-sera escape +0.15), consistent with antibody waning although sparse contrasts preclude separating waning from viral factors (combined maternal and older-adult vaccines vs human-sera escape *r* = +0.59, *p* = 0.06, and vs circulating RSV-B share *r* = +0.54, *p* = 0.09). An illustrative breakthrough-enrichment model (**Figure 3**; assuming 85% susceptible effectiveness) shows how preserved effectiveness (∼84%) can coexist with enriched resistance among hospitalised breakthroughs: France’s 2024–25 surveillance input (1.08%) yields 84.1% RSV-B effectiveness and 6.8% escape among breakthroughs (versus ∼12.5% genotypic RASs in POLYRES-2^4^, while Chile’s 1.61% input gives 9.9%; possible French sample overlap precludes independent validation). Under these assumptions, an illustrative 10% escape level reduces effectiveness to 76.5% (42.6% breakthrough RASs).

**Figure 3:**
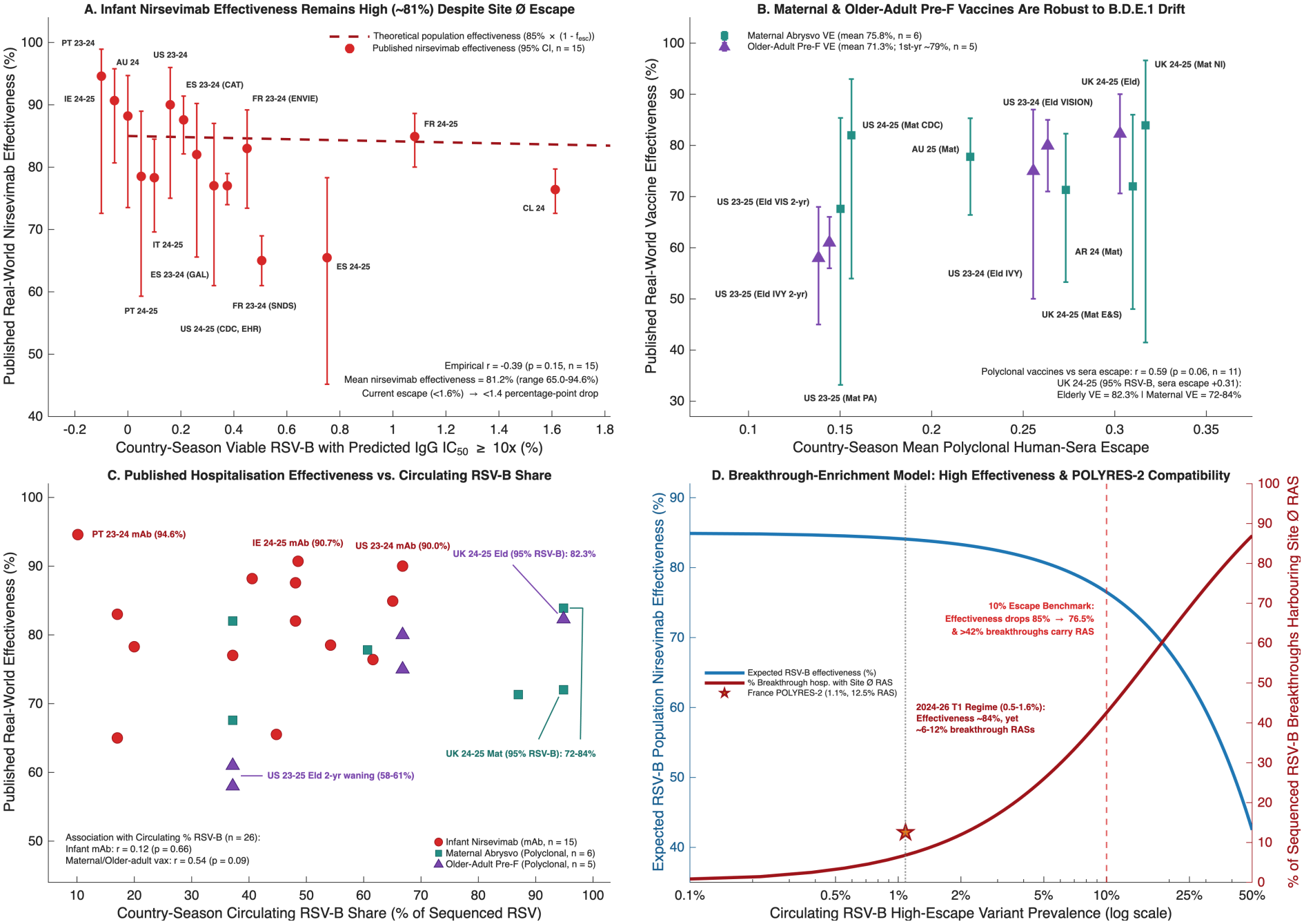
Clinical–genomic mapping of real-world hospitalisation effectiveness and illustrative breakthrough-enrichment model (2023–2026). (A) Published infant nirsevimab hospitalisation effectiveness (n = 15 estimates across 8 countries; mean 81.2%, 95% CIs; studies sharing identical x-values are slightly offset horizontally for visual clarity) versus matched country–season RSV-B ≥ 10× escape (%), with theoretical population effectiveness curve (*E*_0_ = 85%; empirical *r* = −0.39, *p* = 0.15). (B) Published maternal Abrysvo (n = 6, teal squares; mean 75.8%) and older-adult pre-F vaccine (n = 5, purple triangles; first-season 75.0–82.3%; overlapping x-values slightly offset horizontally) vaccine effectiveness (VE) versus matched mean polyclonal human-sera escape, showing UK 2024–25 VE (elderly HARISS 82.3%, maternal 72.0–83.9%) under 94.8% B.D.E.1 alongside US two-season cumulative estimates paired with 2024–25 genomics (CDC IVY 58.0%, CDC VISION 61.0%; combined polyclonal vaccines *r* = +0.59, *p* = 0.06). (C) Intervention-stratified real-world effectiveness across all 26 estimates versus circulating % RSV-B share (infant mAb *r* = +0.12, *p* = 0.66; polyclonal vaccines *r* = +0.54, *p* = 0.09). (D) Theoretical breakthrough-enrichment curve (*E*_0_ = 85%) plotting expected RSV-B population effectiveness (blue, left axis) and breakthrough hospitalisation Site Ø RAS percentage (dark red, right axis) across circulating escape prevalence (log scale). Substituting France’s 2024–25 surveillance proportion (1.08%) yields 84.1% RSV-B effectiveness and 6.8% predicted escape among breakthrough admissions (red star marks ∼12.5% genotypic RASs observed in POLYRES-2 for comparison; Chile’s 1.61% input yields 9.9%); dashed line marks an illustrative 10% circulating-escape reference level (effectiveness 85% to 76.5%, >42% breakthrough RASs).

Paired analysis of 49,102 F + G genomes revealed uncoupled glycoprotein regimes and geographic structure (**Figure 4**; **Figure S4**). Expanding RSV-A A.D.3.* clades accrued 11–16 G substitutions and ∼5.0 N-linked glycosylation motifs at baseline human-sera escape (≈ +0.01), whereas A.D.5.2 (4 motifs) declined (**Figure 4**). Dominant RSV-B B.D.E.1.* combined coupled F+G drift (S190N/S211N/S389P linked to G:P214S/S275P, *r*^2^ = 0.75–0.85), but Site Ø escape mutations (N208D, K68I, N201T, N201S) showed near-zero F–G linkage (*r*^2^ = 0.0004–0.0007), compatible with multiple origins, though low marker linkage alone does not enumerate exact emergence events. Across six continents (2023–2026; n = 15,440 RSV-A, 15,015 RSV-B), mean pairwise Bray–Curtis dissimilarity was high for full G haplotypes (0.956 RSV-A, 0.905 RSV-B) versus F antigenic haplotypes (0.450, 0.358) and clades (0.560, 0.223; **Figure 4**), with RSV-A G divergence peaking in Asia (12.55 substitutions). Hong Kong SAR (n = 66 post-2023) and Chinese mainland (n = 321) recorded 0.00% nirsevimab escape (≥ 5×; max RSV-B 3.92× and 3.05× from B.D.E.1 + R209Q) despite Hong Kong human-sera escape (+0.339) matching US/EU/Chile (+0.317; **Figure 4**; **Figure S5**).

**Figure 4.**
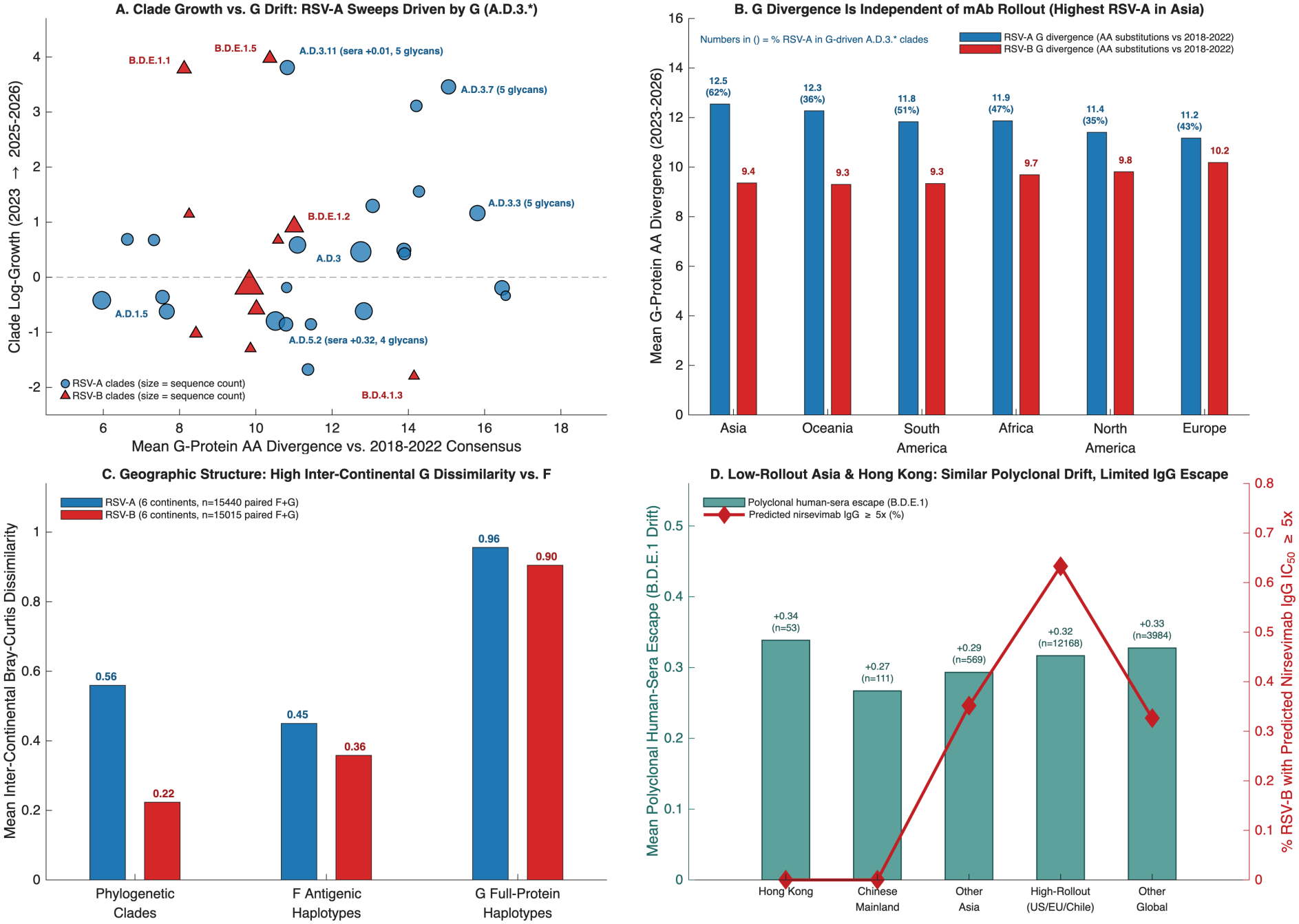
Uncoupled F–G co-evolution, inter-continental G dissimilarity, and Asia/Hong Kong low-rollout baseline (2023–2026). (A) Clade log-growth (2023 → 2025–2026) versus mean G-protein amino acid divergence across RSV-A (blue circles) and RSV-B (red triangles), showing G-driven A.D.3.* expansion (11–16 substitutions, 5 N-linked glycosylation motifs, baseline human-sera escape) versus A.D.5.2 contraction (4 N-linked glycosylation motifs). (B) Mean post-2023 G divergence across six continents for RSV-A (blue; parentheses show % A.D.3.*, peaking in Asia at 12.5 substitutions and 62%) and RSV-B (red). (C) Mean inter-continental Bray–Curtis dissimilarity across 15 continent pairs (2023– 2026; n = 15,440 RSV-A, 15,015 RSV-B paired F+G; 0 = identical frequency distributions, 1 = no overlap) comparing Nextclade clades (0.56 RSV-A; 0.22 RSV-B), F antigenic haplotypes (0.45; 0.36), and full G haplotypes (0.96; 0.90). (D) Low-rollout Asia and Hong Kong post-2023 RSV-B contrast plotting mean polyclonal human-sera escape (teal bars, left axis) against predicted nirsevimab IgG ≥ 5× escape (red diamonds, right axis) across Hong Kong (n = 53), Chinese mainland (n = 111), Other Asia (n = 569), High-Rollout US/EU/Chile (n = 12,168), and Other Global (n = 3,984).

In retrospective evaluation (fitted ≤ 2024, tested on 2025–2026; **Figure 5**), 26-year damped replicator weights (**Table S7**) showed RSV-A clade growth aligned positively with G-HVR2 divergence (standardised 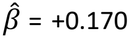, nominal Δ*D* = 73.6), whereas RSV-B weights were positive for polyclonal human-sera escape (+0.310), momentum (+0.288), G-HVR2 divergence (+0.143), and nirsevimab coverage × escape (+0.069), damped by baseline share (−0.184). For held-out 2025–2026 clade shifts, Ridge outperformed replicators with moderate directional AUROC (0.663 for time-decayed F+G Ridge in RSV-A; 0.682, *r* = 0.909 for recent F + G + coverage Ridge in RSV-B; **Figure S6**). In Module 2, adding 1-nt accessibility lifted non-circular whole-F emergence AUROC to > 0.96 without history (> 0.99 full); for RSV-B Site Ø (where predicted IgG fold-change informs both score and ≥ 5× label, reflecting prioritisation consistency rather than clinical validation), DMS plus 1-nt accessibility achieved AUROC 0.975 (0.977 full; Top-20 recall 8/10 vs 3/10). In Module 3, country-coverage models tracked held-out totals (22 vs 26.8 ≥ 10×; 13 vs 16.4 ≥ 50×), and restricting exposure to < 2 years improved descriptive stratification across 2,362 known-age genomes (≥ 10× [n = 10]: 0.664 to 0.864; ≥ 50× [n = 5]: 0.675 to 0.915; **Figure 5**).

**Figure 5:**
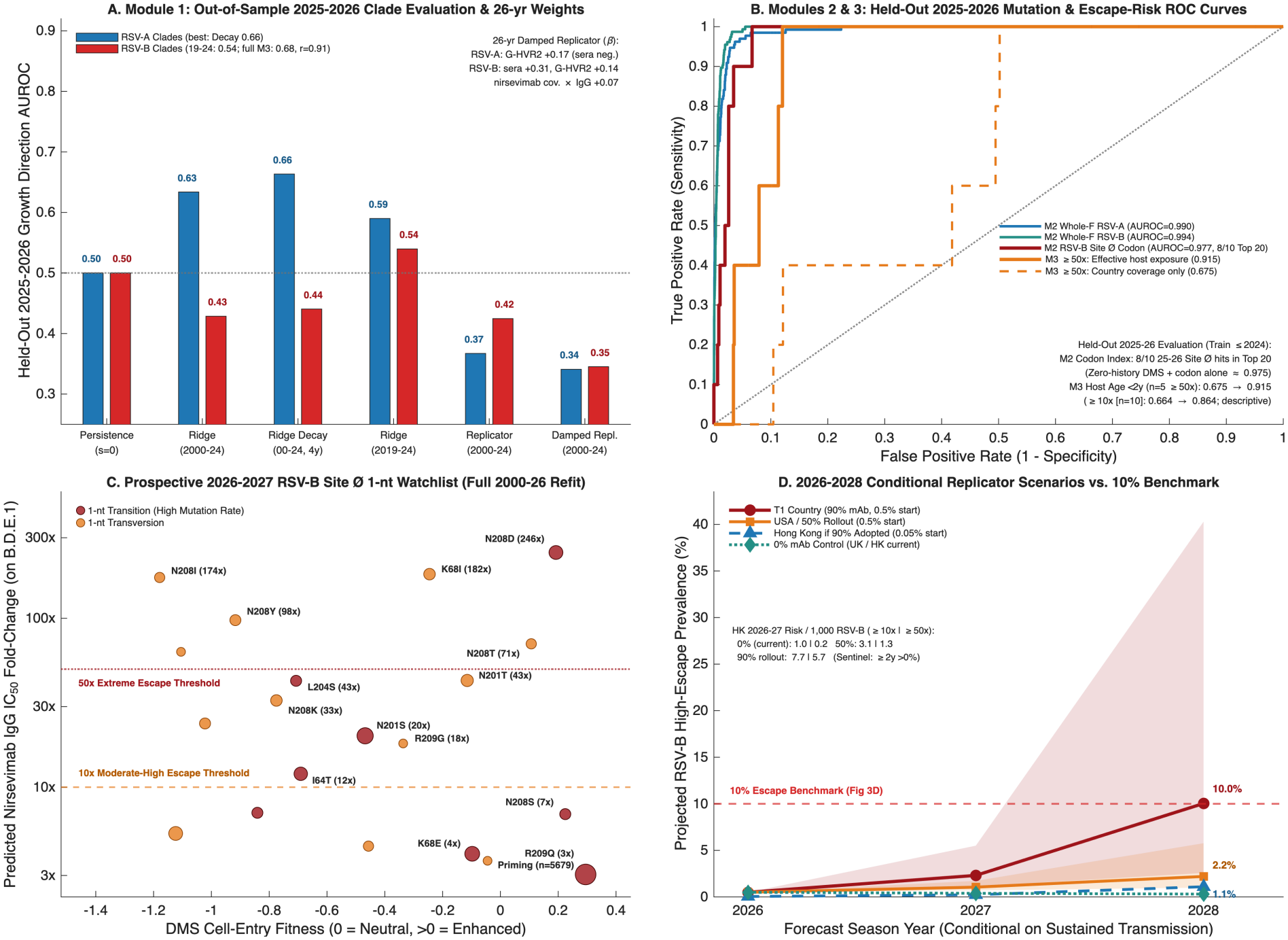
Escape-risk evaluation (2025–2026), prospective 2026–2027 surveillance watchlists, and illustrative 2026–2028 scenarios. (A) Module 1 held-out 2025–2026 clade growth-direction AUROC across six models for RSV-A (blue) and RSV-B (red; legend notes 11-feature 2019–2024 full Ridge AUROC 0.682, *r* = 0.909); inset summarises 26-year damped replicator standardised weights (RSV-A G-protein HVR2 divergence +0.17; RSV-B polyclonal human-sera escape +0.31, G-protein HVR2 divergence +0.14, nirsevimab coverage-by-escape interaction +0.07; Table S7). (B) Held-out 2025–2026 ROC curves for Module 2 (whole-F RSV-A 0.990, RSV-B 0.994; RSV-B Site Ø codon-aware 0.977, 8/10 Top 20 [predicted fold-change enters both score and ≥ 5× label]) and Module 3 (descriptive held-out stratification across 2,362 known-age genomes: effective host exposure [country coverage restricted to children aged < 2 years] 0.915 [solid orange] vs country coverage alone 0.675 [dashed orange] for ≥ 50× [n = 5 events]; ≥ 10× [n = 10 events] 0.664 to 0.864). (C) Prospective 2026–2027 RSV-B Site Ø 1-nt watchlist (2000–2026 refit) plotting DMS cell-entry fitness against predicted IgG fold-change on B.D.E.1, coloured by 1-nt transition (dark red) versus transversion (orange) and sized by log-transformed 2000–2026 sequence count. (D) Near-term 2026–2028 replicator escape trajectories (conditional on sustained transmission; shaded sensitivity bands) for T1 90% mAb (0.50% start, reaching the illustrative 10.0% reference level by 2028), USA 50% (2.2%), Hong Kong 90% (0.05% start, 1.1%), and 0% control (<0.2%); inset lists projected 2026–2027 Hong Kong breakthroughs per 1,000 RSV-B cases (≥10x | ≥50x: 0% = 1.0 | 0.2; 50% = 3.1 | 1.3; 90% = 7.7 | 5.7) and monitoring of individuals aged ≥ 2y for community spread.

Refitting on 2000–2026 data prioritised active (N208D, K68I, N201T, K68E, L204S, I64T) and un-emerged (N201S, N208T/Y/I, R209G) 1-nt Site Ø threats alongside the widespread B.D.E.1 + R209Q backbone (n = 5,679, circulating in Hong Kong SAR and Chinese mainland), where one further 1-nt transition elevates predicted resistance beyond 120-fold (**Figure 5**; **Table S8**). Baseline 2026–2027 extreme-escape benchmarks (≥ 50×) span 4.7–6.7 per 1,000 RSV-B cases in high-rollout settings (France, Ireland, Chile) versus 0.2 per 1,000 in the UK, Argentina, and current Hong Kong (rising to 1.3 and 5.7 per 1,000 under 50% and 90% Hong Kong rollout; **Table S9**). Under illustrative 2026–2028 conditional replicator scenarios, circulating escape approaches the 10% benchmark by 2028 under 90% T1 coverage (10.0%, band 2.6–40.3%; vs 2.2% at 50%, 1.1% in Hong Kong at 90%, and < 0.2% at 0%) only if resistant lineages achieve sustained community transmission (**Figure 5**).

## Discussion

By integrating 61,089 non-embargoed global RSV genomes with equilibrium biophysical modelling, 31-country immunisation coverage, GISAID patient-age metadata, and 26 real-world effectiveness estimates, we bridge the in-vitro avidity threshold from Simonich et al^9^, France’s clinical POLYRES/POLYRES-2 breakthrough cohorts^3,4^, and global genomic surveillance. All 28 viable RSV-B genomes meeting the predicted extreme-escape threshold (≥ 50×) came from five Tier 1 rollout countries, with higher odds at higher coverage (robust to country clustering at ≥ 10×; wider interval at ≥ 50×), while our enrichment model illustrates why preserved population effectiveness (81–85%) can coexist with elevated resistance among hospitalised breakthroughs.

Several patterns are consistent with paediatric breakthrough selection rather than widespread adult spread: all 15 known-age extreme cases were < 2 years versus 0/2,102 (0.00%, 95% CI 0.00–0.18%) in ≥ 2 years in Tier 1 (*p* < 0.01); similar proportions across the highest two coverage bins; low linkage with common G markers (*r*^2^ < 0.001), compatible with Spanish surveillance ^5,6^; and POLYRES-2’s clinical clustering within 90 days post-dose under waning antibody titres ^4^. Crucially, however, our breakthrough-enrichment mechanism offers an alternative explanation: if prophylaxis prevents susceptible hospitalisations, preferential sequencing of paediatric admissions can enrich pre-existing resistant variants without new within-host selection or rising community prevalence. Because age was missing for 13/28 extreme cases, sampling strategy was unrecorded for all 28, and individual prophylaxis records are absent, public genomes alone cannot separate hospital-admission enrichment from within-host selection or limited transmission. Reporting sampling programme, age, and prophylaxis history alongside monitoring individuals aged ≥ 2 years is therefore essential.

These findings directly inform prophylaxis strategy and regional preparedness. No ≥ 10× Site Ø escape was detected in UK or Argentine Abrysvo-only seasons (0/1,823 UK active seasons; 0/120 Argentina) or Tier 1 adults ≥ 60 years (0/1,174; adjusted maternal *p* = 0.52–0.77), consistent with US surveillance ^10^ and AReSVi-006 trial analyses ^11^, and maintained 71.3–83.9% effectiveness under 87.0–94.8% B.D.E.1 dominance. Biophysical modelling indicates strong Site IV buffering for clesrovimab (1.0–1.3× across nearly all 1-nt hits; S443P sole modest shift) and structural orthogonality to Site Ø escape, supporting clinical evaluation of alternating or dual-epitope strategies ^17,30^. In Hong Kong, where interim 2025 guidance deferred universal infant mAb rollout ^22^, establishing routine paired F + G surveillance before universal adoption preserves a clean 0.00% pre-rollout baseline and enables immediate detection of second-hit Site Ø transitions on circulating B.D.E.1 + R209Q lineages.

Our exploratory risk evaluation highlights three surveillance lessons and clear modelling limits. Subtype-specific clade models achieved modest directional AUROCs (0.663–0.682) on the same 2025–2026 window used to compare specifications, requiring prospective validation on future seasons. In Module 2, 1-nt codon constraints improved non-circular whole-F emergence discrimination (AUROC > 0.96 without history), whereas Site Ø watchlist AUROC (0.975–0.977) reflects ranking consistency rather than independent clinical validation because predicted IgG fold-change informs both score and threshold. Age-weighted exposure improved descriptive held-out stratification (+0.240 AUROC), though based on only five extreme test events.

This study has several limitations. First, predicted extreme RSV-B escape remains rare (28 viable genomes across five countries; five held-out known-age cases), so country-clustered coverage intervals are wide and 2026–2028 trajectories are conditional scenarios rather than prospectively verified forecasts. Second, public repositories over-sample hospitalised infants, lack prophylaxis receipt or dosing dates, and lacked sampling-strategy records for all 28 extreme cases (including nine French categorical “<2” submissions during POLYRES-2 recruitment whose overlap with clinical cohorts cannot be excluded); patient age was available for 5,641/16,546 post-2023 RSV-B genomes, and national coverage masks subnational heterogeneity. Third, escape classifications are in-sample-calibrated biophysical predictions (37 nirsevimab, 13 clesrovimab pairs) assuming additive monomeric effects; direct neutralisation testing of clinical isolates, including Asian B.D.E.1 + R209Q + S211N lineages, remains needed. Finally, effectiveness comparisons share limited country–season backgrounds and the enrichment model omits intra-seasonal waning.

In conclusion, predicted extreme RSV-B nirsevimab escape during 2023–2026 was detected exclusively among sequenced cases from rollout countries and, where age was known, in children < 2 years, while real-world effectiveness remained high across mAbs and pre-F vaccines. Sustaining protection through 2026–2028 requires pairing immunisation with age-, prophylaxis-, and programme-stratified paired F + G surveillance, monitoring ≥ 2-year-olds, codon-aware watchlists, and complementary Site IV or polyclonal defences.

## Data Availability

All open RSV sequences are publicly available via Pathoplexus/INSDC, and all DMS and validation datasets are available from Simonich et al. (doi:10.1038/s41586-026-11030-4). Non-embargoed GISAID EpiRSV sequences (n = 26,396 unique EPI_ISL accessions, strictly excluding all records with Publishing Embargo on or later than 1 January 2027) will be cited via an official GISAID EPI_SET DOI generated from gisaid_non_embargo_epi_isl_accessions.txt. Compiled coverage, effectiveness, and summary tables are provided in Supplementary Information.

## Contributors

KL conceived the study, led data curation, biophysical and statistical modelling, and drafted the manuscript. TTYL conceived the study, provided guidance on viral genomics, evolutionary analysis, and F–G co-evolution. JTW provided guidance on study design, epidemiological modelling, and policy interpretation. All authors had full access to all study data, critically revised the manuscript, and approved the final version.

## Data sharing

All open RSV sequences are publicly available via Pathoplexus/INSDC, and all DMS and validation datasets are available from Simonich et al. (doi:10.1038/s41586-026-11030-4) ^9^. Non-embargoed GISAID EpiRSV sequences (n = 26,396 unique EPI_ISL accessions, strictly excluding all records with Publishing Embargo on or later than 1 January 2027) will be cited via an official GISAID EPI_SET DOI generated from gisaid_non_embargo_epi_isl_accessions.txt. Compiled coverage, effectiveness, and summary tables are provided in Supplementary Information; all pure base MATLAB code will be archived on GitHub (https://github.com/kathyleung/2026_12_23_RSV_polymorphism).

## Acknowledgments

This work was supported by the Research Grants Council of the Hong Kong Special Administrative Region, China (General Research Fund, Ref No. 17111524). We thank the originating and submitting laboratories worldwide sharing RSV genomes via Pathoplexus, INSDC/GenBank, and GISAID EpiRSV, and the Bloom laboratory for open RSV F DMS and biophysical resources.

## Supplementary Information

This Supplementary Information provides the complete data-curation rules, mathematical formulations, parameter calibrations, statistical algorithms, and reproducibility instructions needed to replicate all analyses in pure base MATLAB (R2026b) without commercial toolboxes.

### Section S1. Sequence curation, GISAID embargo compliance, Nextclade alignment, quality control, and deduplication

#### S1.1 Data retrieval and GISAID embargo compliance

Raw RSV-A and RSV-B genome records spanning collection years 2000–2026 were compiled on 18 December 2026 from two complementary sources: (i) the open-access Pathoplexus/INSDC repository (39,479 RSV-A and 29,707 RSV-B raw records)^26^, and (ii) 13 local GISAID EpiRSV export batches (22,202 RSV-A and 23,096 RSV-B raw records after unique EPI_ISL accession deduplication).

To enforce strict GISAID data-use compliance, Publishing Embargo until dates were read from every patient-status metadata batch and cross-checked against all corresponding dates/location exports. Where both exports carried a valid calendar embargo date (YYYY-MM-DD) for the same EPI_ISL accession, the later date was retained. In the primary embargo-free dataset, all 398 raw records carrying an active publishing embargo (1 January 2027 or later; 284 RSV-A and 114 RSV-B) were excluded prior to quality control, deduplication, and all downstream analyses, retaining 44,900 non-embargoed GISAID records (21,918 RSV-A; 22,982 RSV-B). A stricter sensitivity analysis excluding all 1,658 records carrying any historical or expired embargo tag (1,074 RSV-A and 584 RSV-B) confirmed identical epidemiological and statistical conclusions.

#### S1.2 Nextclade alignment and F-protein quality control

All open and non-embargoed GISAID nucleotide sequences were aligned against the official Nextclade v3.30.0 RSV-A and RSV-B reference datasets^27^, generating per-sequence whole-genome nucleotide substitution lists, frameshift counts, phylogenetic clade assignments, and translated F and G amino acid sequences.

Each sequence was filtered by six sequential quality-control criteria:

1. **Host:** blank or case-insensitively matching “human” or “homo sapiens”.
2. **Collection window:** parsed four-digit collection year *y* between 2000 and 2026 inclusive (2000 ≤ *y* ≤ 2026).
3. **Full-length F translation:** translated F protein length equal to 574 or 575 amino acids (allowing for a trailing stop codon).
4. **No frameshifts:** zero insertion/deletion frameshifts reported by Nextclade.
5. **No internal ectodomain stop codons:** zero premature stop codons inside the 504-residue F ectodomain (full-length F amino acid positions 26–529).
6. **Ectodomain completeness:** at least 90% (≥454/504 positions) unambiguous canonical amino acids (the 20 standard amino acids).

Complete coverage across the two primary monoclonal antibody epitopes (zero ambiguous residues across Site Ø [positions 62–69 and 196–212] and Site IV [positions 422–471]) was tracked alongside canonical RSV F antigenic domains: Site Ø (62–69, 196–212), Site I (27–45, 312–318, 378–389), Site II (254–277), Site III (46–54, 301–311, 345–353, 367–378), Site IV (422–471), Site V (55–61, 146–194, 287–300), and p27 (110–136), with contact-residue annotations for nirsevimab (positions 64, 65, 67, 68, 201, 206, 208, 209, 211, and 213) and clesrovimab (positions 426, 428, 429, 432, 434, 436, 439, 443, 446, and 447).

#### S1.3 Two-stage cross-database deduplication

To merge open-access (Pathoplexus/INSDC) and non-embargoed GISAID EpiRSV records without double-counting dual-submitted isolates, all quality-controlled open-access records were retained as the anchor set, and a quality-controlled GISAID record was discarded if it matched any open-access record by either of two deterministic rules:

1. **Rule 1 (whole-genome substitution fingerprint match):** identical subtype, exact calendar collection date (YYYY-MM-DD), country name (case-insensitive), and complete Nextclade whole-genome nucleotide substitution profile (evaluated whenever the full calendar date and country were recorded and the substitution profile string was at least 20 characters long).
2. **Rule 2 (standardised strain-identifier match):** identical subtype, collection year, and standardised isolate identifier, obtained by lowercasing the strain name, removing leading virus/subtype prefixes (hRSV/A/, RSV/B/, etc.) and trailing year/date suffixes, extracting the final slash-delimited lab identifier, stripping non-alphanumeric characters, and requiring at least five characters (excluding synthetic Pathoplexus identifiers).

Across RSV-A and RSV-B combined, deduplication removed 18,037 overlapping GISAID records (17,975 by Rule 1; 62 by Rule 2) and added 26,396 unique non-embargoed GISAID genomes to 34,693 open-access genomes, yielding 61,089 unique quality-controlled F genomes (Table S1).

### Section S2. Dual-reference DMS scoring, cell-entry viability, and equilibrium bivalent-IgG avidity calibration

#### S2.1 Dual-reference DMS scoring and viability filtering

Each quality-controlled RSV F ectodomain sequence spans 504 amino acid sites (corresponding to full-length F residues 26–529), indexed by *j* ∈ {1, …, 504}. We represent any observed viral sequence as an ordered amino acid vector *x* = (*x*_**1**_, …, *x*_**504**_), where *x*_***j***_ denotes the amino acid present at site *j* in sequence *x*. We define two reference sequences of the same length:

1. **DMS experimental reference sequence** 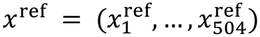 (the RSV-A Long strain used in Simonich and colleagues’ deep mutational scanning experiments ^9^), where 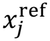 is the reference amino acid at site *j*.
2. **Pre-rollout subtype consensus sequence** *x*^*cons,(s)*^ = (*x*_**1**_^*cons,(s)*^, …, *x*^*cons,(s)*^_504_) for each subtype *s* ∈ {RSV-A, RSV-B}, where *x*^*cons,(s)*^_***j***_ is the modal (most frequent) unambiguous amino acid at site *j* across all QC-passing 2018–2022 genomes of subtype *s*.

Simonich and colleagues’ deep mutational scanning maps provide lookup matrices *M*^*(m)*^ ∈ ℝ^504×20^ for each assay *m* (14 monoclonal antibody Fab and IgG assays across seven antibodies plus the pooled 12-sera polyclonal human serum average) and *M*^*ce*^ ∈ ℝ^504×20^ for unclipped pseudovirus cell-entry function. Here, *M*^*(m)*^_***j***,***u***_ denotes the measured escape score for amino acid *u* at site *j* in assay *m*, and *M*^*ce*^_***j***,***u***_ denotes the corresponding cell-entry fitness score.

For every unique F ectodomain sequence *x* of subtype *s*, we first compute its cumulative escape score relative to the RSV-A Long reference *x*^*ref*^ by summing single-site score differences across all sites *j* where sequence *x* differs from *x*^*ref*^ (i.e., 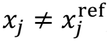, restricted to non-missing DMS entries):

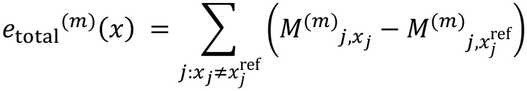

Because naturally circulating RSV-B differs from RSV-A Long at many conserved background residues even prior to antibody deployment, we also compute the consensus-referenced escape shift Δ*e*^*(m)*^(*x*) by subtracting the subtype’s 2018–2022 consensus baseline score *e*_**total**_^*(m)*^(*x*^*cons,(s)*^):

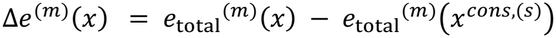

Under this dual-reference convention, Δ*e*^*(m)*^(*x*) = 0 represents a typical pre-rollout circulating virus of subtype *s*, and positive values quantify additional antigenic escape accrued beyond the 2018–2022 baseline. To guard against sequencing artefacts or severely deleterious dead-end mutations inflating escape counts, we evaluate the lowest (most deleterious) single-site cell-entry fitness change across all sites *j* where sequence *x* differs from its subtype consensus *x*^*cons,(s)*^ (i.e., *x*_***j***_ ≠ *x*_***j***_^*cons,(s)*^):

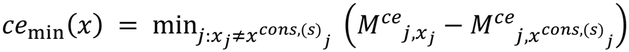

setting *ce*_**min**_(*x*) = 0 if *x* = *x*^*cons,(s)*^ or if all single-site differences are non-negative. Sequences with *ce*_**min**_(*x*) ≥ −1.5 are classified as functionally viable (*n* = 30,565 all-years and 15,988 post-2023 RSV-A; *n* = 16,546 post-2023 RSV-B).

#### S2.2 Equilibrium mass-action bivalent-IgG avidity and ligand-depletion model

Monomeric Fab (single-arm) binding loss does not translate linearly to bivalent IgG (two-arm) neutralisation loss when baseline antibody affinity lies in the tight-binding or bivalent-avidity regime^9,28^. Consider an antibody *a* ∈ {nirsevimab, clesrovimab} acting on subtypes *s* ∈ {RSV-A, RSV-B} with baseline wild-type monomeric Fab dissociation constant *K*_***D***,***a***,***s***_ (where lower *K*_***D***_ denotes tighter binding). Let Δ*e*_**Fab**_(*x*) = Δ*e*^(a−Fab)^(*x*) denote sequence *x*’s consensus-referenced cumulative Fab DMS escape score, and let *α*_***a***_ > 0 be the calibrated scaling slope converting DMS escape units into log_**10**_ fold-change in monomeric binding affinity. Sequence *x*’s predicted monomeric affinity fold-loss *f*_**mut**_(*x*) (with *f*_**mut**_ = 1 for wild-type) and effective monomeric dissociation constant *K*_**D**,**Fab**_^*eff*^(*x*) are

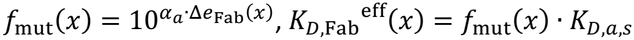

When a bivalent IgG molecule binds to an F trimer on the viral surface, engagement of the first arm tethers the second arm adjacent to neighbouring epitopes at an effective local concentration *c*_***eff***,***a***_. In addition, neutralising 50% of virions in an assay containing total viral epitope concentration *v*_***total***,***a***_ requires at least *v*_***total***,***a***_/2 antibody molecules, imposing a tight-binding ligand-depletion sensitivity floor. Under equilibrium mass-action binding, the effective bivalent IgG dissociation constant *K*_**D**,**IgG**_^*eff*^(*x*) and observable neutralisation concentration IC_**50**,**IgG**_^*obs*^(*x*) are

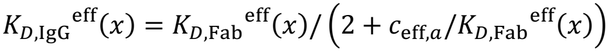

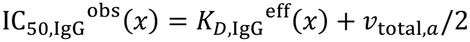

Finally, the predicted bivalent IgG neutralisation fold-change *FC*_**IgG**_(*x*) of sequence *x* relative to its subtype wild-type (*f*_**mut**_ = 1) is

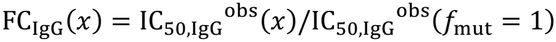

Because nirsevimab binds wild-type RSV-A nearly 100-fold more tightly than RSV-B (Table S2), moderate Fab losses in RSV-A remain buffered beneath the avidity and ligand-depletion floor (*FC*_**IgG**_ ≈ 1), whereas equivalent Fab losses in RSV-B exceed the buffering regime and produce large increases in IC_**50**,**IgG**_^*obs*^.

#### S2.3 Three-step calibration protocol

Model parameters were calibrated directly from Simonich and colleagues’ experimental neutralisation tables using measurements with quantifiable (non-censored) IC_**50**_ values:

1. **Baseline wild-type *K***_***D***,***a***,***s***_: geometric mean of empirical wild-type Fab IC_**50**_ measurements across RSV-A reference controls (Long F WT, Long GS4, A2020) and RSV-B reference controls (B1 F WT, B2024).
2. **DMS-to-Fab slope *α***_***a***_: zero-intercept ordinary least-squares regression 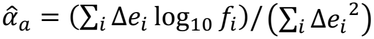 across all quantifiable single-mutant Fab calibration assays *i*, where Δ*e*_***i***_ is the mutant’s DMS Fab escape score and *f*_***i***_ is its experimentally measured Fab IC_**50**_ fold-change.
3. **Avidity concentration *c***_***eff***,***a***_ **and epitope floor *v***_***total***,***a***_: Nelder-Mead simplex optimisation^31^ minimising the mean squared error between predicted log_**10**_ IC_**50**,**IgG**_^*obs*^ and empirically measured log_**10**_ IC_**50**,**IgG**_ across all quantifiable paired Fab-IgG measurements (*n* = 37 for nirsevimab; *n* = 13 for clesrovimab).

### Section S3. Rollout-tier definitions, 31-country hemisphere-aware coverage dataset, and Binomial logistic regression

#### S3.1 Rollout tiers and hemisphere-aware season assignment

Countries were assigned to four mutually exclusive 2023–2026 prophylaxis rollout tiers:

1. **Tier 1 (Early universal or high-uptake infant nirsevimab, 13 countries):** France, Spain, USA, Chile, Luxembourg, Ireland, Belgium, Portugal, Italy, Germany, Austria, Switzerland, and Canada.
2. **Tier 2 (High-income country comparators with vaccination but delayed mAb, 8 countries):** United Kingdom, Australia, New Zealand, Netherlands, Sweden, Norway, Denmark, and Finland.
3. **Tier 3 (Low-rollout Asia):** Asia region (including Hong Kong SAR and Chinese mainland).
4. **Tier 4 (Minimal-rollout Africa and Latin America):** Africa and South America regions excluding Chile.

For the 31-country coverage panel (30 countries with post-2023 viable RSV-B genomes, representing 88.1% of post-2023 viable RSV-B genomes; **Table S3a**; full 146 country–season rows in Supplementary_Data.xlsx), collection month (1–12) was parsed from the calendar date (defaulting to June when only collection year *y* was recorded). Southern Hemisphere countries (Chile, Australia, South Africa, Brazil, Argentina, Peru, New Zealand, Uruguay, Paraguay, Bolivia, Ecuador, Botswana, Mozambique, Zambia, and Zimbabwe) were assigned calendar-year RSV seasons (YYYY; seasons ≥ 2024 classified as post-rollout). Northern Hemisphere countries were assigned epidemiological RSV seasons spanning 1 July to 30 June, denoted *y*_*start*_ − (*y*_*start*_ + 1), where the season starting year is *y*_*start*_ = *y* − 1 for January–June and *y*_*start*_ = *y* for July–December, with *y*_*start*_ ≥ 2023 classified as post-rollout.

### S3.2 Confidence intervals, Fisher’s exact tests, and Binomial logistic regression

For any stratum with *k* escape genomes out of *n* viable genomes (observed proportion 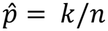), 95% Wilson score confidence intervals ^32^ were computed using the two-sided standard normal critical value *z* = 1.96:

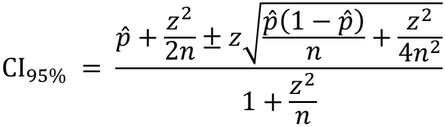

Two-sided Fisher’s exact test *p*-values for any 2 × 2 contingency table with row counts (*a, b*) in group 1 (row total *n*_1_ = *a* + *b*) and (*c, d*) in group 2 (row total *n*_2_ = *c* + *d*), total escape events *k*_1_ = *a* + *c*, and grand total *N* = *n*_1_ + *n*_2_ were computed exactly using log-gamma hypergeometric probabilities:

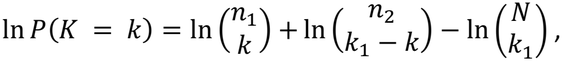

summing *P*(*K* = *k*) over all feasible counts *k* whose probability under the null hypothesis did not exceed that of the observed count *a*. For example, when comparing post-2023 viable RSV-B extreme escape (≥ 50 ×) in Tier 1 versus non-Tier-1 countries, row 1 comprises Tier 1 genomes (*a* = 28 escapes, *b* = 9,716 non-escapes; *n*_1_ = 9,744) and row 2 comprises non-Tier-1 genomes (*c* = 0 escapes, *d* = 6,802 non-escapes; *n*_2_ = 6,802), giving *k*_1_ = 28 total escapes among *N* = 16,546 genomes; summing all table configurations at least as extreme as (28, 0) yields *p* < 0.01.

Dose–response relationships between country–season immunisation coverage and viable RSV-B escape were estimated via unpenalised Bernoulli logistic regression across individual genomes *i* ∈ {1, …, *n*}. Let *y*_*i*_ ∈ {0, 1} indicate whether genome *i* exceeded the escape threshold *τ* ∈ {10 ×, 50 ×} (i.e., *y*_*i*_ = 1 if FC_IgG,*i*_ ≥ *τ* and 0 otherwise), and let **x**_*i*_ denote the vector of country–season coverage predictors scaled per +10 percentage points (coverage percentage divided by 10). With intercept *β*_0_ and log-odds slope vector ***β***, the escape probability and negative log-likelihood −*ℓ*(*β*_0_, ***β***) are

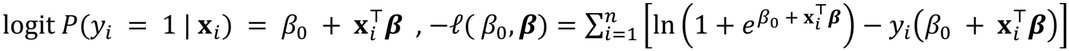

minimised numerically via Nelder–Mead simplex optimisation (tolerance 10^−10^, up to 4,000 iterations). Odds ratios per +10 percentage-point coverage increase equal 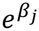. Asymptotic 1-degree-of-freedom likelihood-ratio test (LRT) statistics Λ = 2(*ℓ*_full_ − *ℓ*_reduced_) comparing the maximised log-likelihood with and without a given predictor yielded two-sided *p*-values 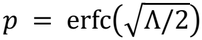, where erfc(·) is the complementary error function. In multivariable models, infant nirsevimab coverage and maternal Abrysvo vaccination coverage were entered jointly, testing each predictor by dropping it from the joint model (**Table S3b**).

### S3.3 Country-level clustering and leave-one-country-out sensitivity analysis

Because immunisation coverage varies at the country–season level and only five countries (France 10, Spain 7, USA 7, Chile 3, Ireland 1) contributed ≥ 50× events across 75 post-rollout country–seasons (30 countries; n = 14,577 viable RSV-B), we conducted a country-level sensitivity analysis using Firth bias-reduced grouped binomial logistic regression (maximising the grouped binomial log-likelihood plus 0.5 ln det *I*) paired with delete-one-country jackknife 95% confidence intervals (*t* critical value 2.0452 with df = 29 across all 30 countries) and leave-one-event-country-out refits. At the ≥ 10× threshold (48 events), infant nirsevimab coverage remained positively associated with predicted escape after country-level clustering (univariate Firth OR 1.24 per +10%, jackknife 95% CI 1.07–1.44; adjusted for maternal Abrysvo OR 1.25, 95% CI 1.08–1.43; leave-one-event-country-out range 1.22–1.29; adjusted maternal Abrysvo OR 1.03, 95% CI 0.74–1.45). At the rarer ≥ 50× threshold (28 events), univariate Firth OR was 1.40 (jackknife 95% CI 1.02–1.91; leave-one-event-country-out range 1.38–1.61), whereas the maternal-adjusted Firth OR was 1.43 with a wider country-jackknife interval spanning unity (95% CI 0.96–2.14; leave-one-event-country-out point estimates: omit France 1.39, Chile 1.42, Ireland 1.43, Spain 1.47, USA 1.74; adjusted maternal Abrysvo OR 1.12, 95% CI 0.71–1.78). Country-clustered intervals account for within-country dependence across seasons but do not correct for unmeasured sequencing-programme differences.

## Section S4. GISAID patient-age metadata parsing, 2 × 2 age-stratified surveillance comparison, and sampling-strategy audit

Patient-level metadata (sex, patient age, patient status, and sampling strategy) were merged across all 13 GISAID patient-status metadata exports by unique EPI_ISL accession. After discarding blank or uninformative age entries (unknown, n/a, none, not provided, missing, or -), free-text patient age strings were converted into two variables, a binary paediatric indicator (I_<2*y*_ = 1 for age < 2 years, 0 for ≥ 2 years) and a continuous numerical age in years, using a six-step deterministic parsing hierarchy:

1. **Categorical < 2 years labels** (French submissions reporting “<2”): assigned I_<2*y*_ = 1 with continuous numerical age left missing (included in the 2 × 2 contingency table for the < 2 vs ≥ 2 years test, but excluded from exact < 1 vs 1–4 years numeric stratification).
2. **Months** (e.g., “6 months”, “10 mo”, “7m” with numerical value *a*_raw_): continuous age = *a*_raw_/12 years; I_<2*y*_ = 1 if *a*_raw_/12 < 2, else 0.
3. **Weeks** (e.g., “8 weeks”, “6 wk” with value *a*_raw_): continuous age = *a*_raw_/52 years; I_<2y_ = 1.
4. **Days** (e.g., “14 days” with value *a*_raw_): continuous age = *a*_raw_/365 years; I_<2y_ = 1.
5. **Infants under 1 year** (“<1”, “0”, or “0.0”): continuous age assigned midpoint 0.25 years; I_<2y_ = 1.
6. **Direct numeric age in years** (leading value *a*_raw_ between 0 and 110): continuous age = *a*_raw_ years; I_<2y_ = 1 if *a*_raw_ < 2, else 0.

Clinical care setting was classified from concatenated patient status and sampling strategy fields (hospitalised/severe acute respiratory infection if mentioning hospital, inpatient, SARI, ICU, ward, pneumonia, or deceased; outpatient/acute respiratory infection if mentioning outpatient, ambulatory, ILI, or ARI without hospitalisation). For the 2 × 2 age-stratified surveillance comparison on post-2023 viable RSV-B genomes (n = 5,641), exact two-sided Fisher’s tests compared children aged < 2 years versus individuals aged ≥ 2 years separately within Tier 1 countries (n = 3,430) and within non-Tier-1 control countries (n = 2,211) (Table S4a), supplemented by a formal Tier 1 × age (< 2 years) logistic interaction test on the ≥ 10× endpoint (where all four cells were non-zero). Exact numerical ages within Tier 1 (n = 3,003) were further stratified into four brackets: infants (< 1 year), toddlers (1–4 years), older children and adults (5–59 years), and older adults (≥ 60 years) (**Table S4b**).

To test formally whether paediatric enrichment differed between rollout and non-rollout settings rather than comparing subgroup p-values, we fitted a grouped binomial logistic model with a Tier 1 × age (< 2 years) interaction on the 5,641 known-age post-2023 viable RSV-B genomes at ≥ 10× (where all four cells were non-zero), confirming a statistically significant interaction (ratio of odds ratios 34.9, 95% Wald CI 2.37–513.3, asymptotic interaction LRT 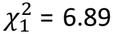, *p* < 0.01; Firth-penalised ROR 25.5). Auditing GISAID sampling strategy fields across all 16,546 post-2023 viable RSV-B genomes classified 890 records as explicit baseline or sentinel surveillance (239 Tier 1 [1 ≥ 10×, 0 ≥ 50×; known-age < 2y 0/64, ≥ 2y 0/133]; 651 non-Tier-1 [0 ≥ 10×, 0 ≥ 50×; < 2y 0/294, ≥ 2y 0/253]), 891 as other stated non-sentinel strategies (170 Tier 1 [0 ≥ 10×, 0 ≥ 50×]; 721 non-Tier-1 [1 ≥ 10×, 0 ≥ 50×]), and 14,765 as unknown or unrecorded (9,335 Tier 1 [43 ≥ 10×, 28/28 ≥ 50×]; 5,430 non-Tier-1 [8 ≥ 10×, 0 ≥ 50×]). Thus, zero ≥ 50× cases occurred in explicitly tagged routine surveillance, preventing a routine-only sensitivity estimate. Finally, all 427 Tier 1 categorical “<2” records originated from France and included nine of the 15 known-age ≥ 50× cases (collected 9 December 2024 to 13 January 2025, within the POLYRES-2 recruitment window; the tenth French ≥ 50× case was collected 10 November 2023 without recorded age); without a cohort-to-accession crosswalk, sample independence between GISAID French submissions and POLYRES-2 cannot be established.

## Section S5. Clinical effectiveness genomic matching and breakthrough-enrichment model derivation

Twenty-six published 2023–2026 real-world hospitalisation effectiveness estimates across 10 countries (15 infant nirsevimab, six maternal Abrysvo, and five older-adult pre-F vaccine estimates) were matched to viable RSV-A and RSV-B genomes from the exact same country and hemisphere-aware season. The 15 infant, six maternal, and five older-adult estimates represent 12, four, and three distinct country–season genomic summaries, respectively. Within each intervention stratum, descriptive unweighted Pearson correlations (*r*) between published effectiveness and matched country–season genomic summaries (percentage of viable RSV-B genomes with predicted nirsevimab IgG fold-change ≥ 10× or ≥ 50×, percentage circulating RSV-B share, and mean polyclonal human-sera escape) were summarised with nominal two-sided *t*-tests with *ν* = *n* − 2 degrees of freedom using the regularised incomplete beta function *I*_*u*_(*ν*/2, 1/2):

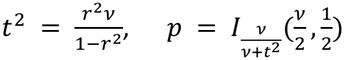

To relate the circulating prevalence of RSV-B escape variants *f*_esc_ ∈ [0, 1] to both population-level mAb effectiveness and the proportion of breakthrough hospitalisations carrying escape substitutions, consider a homogeneous baseline mAb hospitalisation effectiveness *E*_0_ against susceptible wild-type RSV-B (relative risk 1 − *E*_0_) and complete loss of protection (*E*_esc_ = 0, relative risk 1) against escape variants. Assuming equal baseline hospitalisation risk per infection in untreated infants, the overall relative risk (RR_pop_) in immunised infants is the prevalence-weighted average

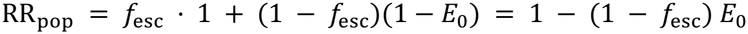

giving population-level RSV-B effectiveness

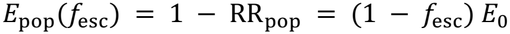

By Bayes’ theorem ^33,34^, the conditional probability *p*_RAS|btk_(*f*_esc_) that an RSV-B hospitalisation occurring in an immunised infant (a breakthrough case, denoted btk) carries a resistance-associated substitution (RAS) is

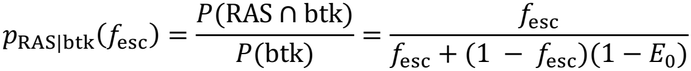

Setting *E*_0_ = 0.85 yields a breakthrough enrichment factor of (1 − *E*_0_)^−1^ ≈ 6.67 × when *f*_esc_ is small: substituting France’s 2024–25 surveillance proportion (*f*_esc_ = 1.08%), population RSV-B effectiveness remains *E*_pop_ = 84.1% (< 1 percentage-point attenuation) and predicted escape among breakthrough admissions reaches *p*_RAS|btk_ = 6.8% (versus ∼12.5% genotypic RASs observed in POLYRES-2; substituting Chile’s 1.61% surveillance proportion gives 9.9%). Because surveillance proportions may enrich hospitalised cases and sample overlap with POLYRES-2 cannot be excluded, this calculation illustrates compatibility rather than independent validation. Across all RSV (both subtypes combined), total effectiveness attenuation scales by the overall share of escape variants among all RSV infections: Δ*E*_all_ = *f*_esc,all_ *E*_0_.

## Section S6. Paired F–G co-evolution, N-glycan sequons, linkage disequilibrium, and Bray–Curtis dissimilarity

Translated G-protein sequences from open-access and non-embargoed GISAID Nextclade alignments were matched by accession to the 61,089 quality-controlled F genomes. For each subtype, we identified the modal full-length G alignment length and removed any trailing stop codon to define the core G-protein length. Paired G sequences were retained if they matched the subtype’s modal length, contained ≤ 10% non-canonical non-gap characters, and had ≥ 250 valid canonical amino acids (yielding 49,102 paired genomes: 25,213 RSV-A and 23,889 RSV-B; relaxed to ≥ 200 valid residues in the historical 2000–2026 clade panel to preserve early pre-duplication genomes).

Putative N-linked glycosylation sites were counted on ungapped valid amino acid sequences as all unambiguous triplets matching asparagine (N), followed by any amino acid except proline (*X* ≠ P), followed by serine (S) or threonine (T) (motif N-X-[S/T]). Overall G-protein amino acid divergence and C-terminal hypervariable region 2 (HVR2) divergence (from residue 187 to the C-terminus in F–G summary tables; from residue 210 to the C-terminus in clade-growth panels) were computed as Hamming amino acid differences across valid residues relative to the 2018–2022 subtype G consensus (or relative to the 2000–2010 ancestral consensus in the 26-year forward-monotonic benchmark).

To quantify F–G marker co-occurrence across 2018–2026 paired genomes, every polymorphic G amino acid substitution with minor allele frequency ≥ 2% was coded as a binary presence/absence indicator *g*_*j*_ ∈ {0, 1} (for G polymorphism *j*). For each focal F substitution indicator *f*_*k*_ ∈ {0, 1}, maximum linkage disequilibrium ^35^ was computed as the largest squared Pearson correlation across all common G polymorphisms:

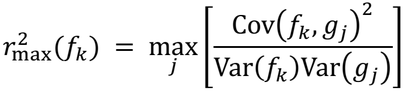

where Cov(·,·) and Var(·) denote sample covariance and variance across paired genomes. Values near 1 indicate tight clonal co-inheritance with a specific G background, whereas values near 0 reflect low linkage with common G markers (compatible with independent origins, though marker linkage alone does not enumerate exact emergence events). Inter-continental genetic differentiation across the six continents (North America, Europe, Asia, Oceania, Africa, and South America; 2023–2026 paired genomes: 15,440 RSV-A and 15,015 RSV-B) was quantified by mean pairwise Bray–Curtis dissimilarity ^36^ across all 15 continent pairs (*r*_1_, *r*_2_). Letting 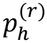 denote the relative frequency of clade or haplotype *h* in continent *r*, pairwise Bray–Curtis dissimilarity is

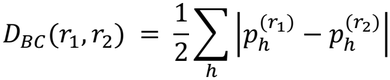

which ranges from 0 (identical composition) to 1 (zero shared clades or haplotypes).

## Section S7. Escape-risk evaluation (≤ 2024 → 2025–2026), prospective watchlists, and illustrative 2026–2028 conditional scenarios

To prevent temporal data leakage during retrospective evaluation, every model parameter, feature standardisation (mean *μ* and standard deviation *σ*), consensus codon table, and regularisation penalty *λ* was estimated exclusively from sequences collected on or before 31 December 2024 and evaluated on held-out 2025–2026 sequences. Because the 2025–2026 window was also used to compare candidate specifications prior to refitting on 2000–2026 data, these metrics represent retrospective evaluation rather than an untouched prospective validation; conditional 2026–2028 scenarios require future-season verification.

## S7.1 Module 1: Regional clade turnover (Ridge regression vs frequency-damped multinomial replicator)

Regional clade-transition blocks (*r, t* → *t* + 1) were constructed across the six continents *r* and consecutive years *t*, letting *N*_*r,t*_ denote the total sequence count in continent *r* during year *t* and *k*_*r,c,t*_ denote the sequence count of clade *c* in continent *r* during year *t*. Each block required *N*_*r,t*_, *N*_*r,t*+1_ ≥ 25 (≥ 20 in the 2000–2026 long-horizon benchmark) and at least two active competing clades *c* with starting count *k*_*r,c,t*_ ≥ 3 (≥ 2 in the 2000–2026 benchmark) and starting share *p*_*r,c,t*_ = *k*_*r,c,t*_/*N*_*r,t*_ ≥ 1.5%. Training blocks spanned *t* ∈ [2001, 2023] (or [2019, 2023] in the recent window), and the held-out test block evaluated *t* = 2024 → 2025–2026.

Using Laplace-smoothed clade frequencies 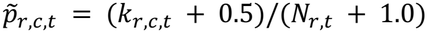 and corresponding log-odds *η*_*r,c,t*_ = ln 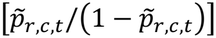, the Ridge regression target *y*_*i*_ for observation *i* = (*r, c, t*) was annual logit growth Δ*η*_*r,c,t*_ = *η*_*r,c,t*+1_ − *η*_*r,c,t*_. Eleven clade-level features were constructed (**Table S6**), and four nested models were compared: M0 persistence 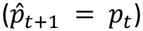, M1 F-DMS only (features 1–5), M2 F+G (features 1–8), and M3 full F+G+momentum+coverage (features 1–11). Given the standardised feature matrix 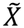 (with an unpenalised intercept column), diagonal observation weight matrix *W*, and regularisation penalty *λ* applied via *D* = diag(0, 1, …, 1), the weighted Ridge regression ^37^ coefficient vector 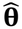 is

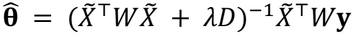

We evaluated both uniform weights (*W* = *I*) and 4-year exponential time-decay weights 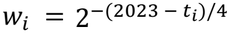, selecting *λ* ∈ {0.5, 2, 10, 30, 100, 300} strictly by leave-one-year-out cross-validation within ≤ 2024. Predicted next-season clade shares within each regional block were obtained by transforming predicted log-odds back to probabilities 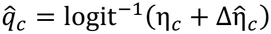 and renormalising 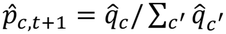.

For mechanistic comparison and 26-year evolutionary attribution, we fitted a discrete-time Wright–Fisher multinomial replicator model ^29,38–40^ in which each clade *c* within block *b* = (*r, t*) has linear fitness advantage 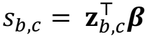 (where **z**_*b,c*_ is the standardised feature vector and ***β*** is the fitness weight vector) and predicted next-season share

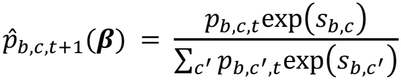

Parameters were estimated by minimising the L2-penalised multinomial negative log-likelihood summed across all blocks using capped effective block weights *w*_*b,c*_ = min(*N*_*b,t*+1_, 200) *p*_*b,c,t*+1_ (preventing densely sampled continents such as Europe and North America from dominating Asia and Africa):

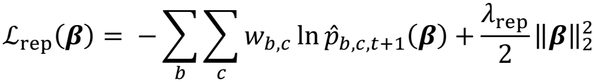

with regularisation *λ*_rep_ = 20 for out-of-sample 2000–2024 evaluation and *λ*_rep_ = 0.5 (half-penalty 0.25) for full 2000–2026 descriptive attribution (**Table S7**). Because capped block weights and L2 penalisation depart from an exact unpenalised likelihood, drop-one deviance changes (Δ*D*) are reported as descriptive feature-importance metrics rather than formal parametric *χ*^2^ significance tests. Out-of-sample accuracy was evaluated by share Pearson *r*, share root-mean-square error (RMSE, in percentage points), block-weighted Kullback–Leibler divergence, directional accuracy, and tie-adjusted Mann–Whitney AUROC for positive growth (Δ*η*_obs_ > 0).

## S7.2 Module 2: Genetic-code codon constraints, whole-F emergence, and Site Ø / Site IV watchlists

For each of the 504 F ectodomain sites, the pre-2025 subtype consensus nucleotide triplet (codon) was compared against all 64 triplets of the standard genetic code. For every candidate amino acid substitution from wild-type *u*_wt_ to mutant *u*_mut_ with a measured DMS cell-entry score (approximately 9,300 candidates per subtype), we computed three genetic-code accessibility quantities: (i) the minimum single-nucleotide substitution distance *d*_nt_ ∈ {1, 2, 3}; (ii) a binary 1-nt accessibility indicator *I*_1nt_ = 1 if *d*_nt_ = 1 (and 0 otherwise); and (iii) a binary 1-nt transition indicator *I*_1Ts_ = 1 if a 1-nt path exists via a higher-rate purine–purine (A↔G) or pyrimidine–pyrimidine (C↔T) transition (and 0 otherwise).

For whole-F circulating emergence (defined as ≥ 3 observed viable genomes carrying the substitution in the target window), we constructed an eight-feature vector combining consensus-referenced DMS cell-entry fitness (*ce*), non-negative polyclonal human-sera DMS escape (*hs*), predicted nirsevimab IgG escape (log_10_ max(1, FC_IgG_)), 1-nt accessibility (*I*_1nt_), 1-nt transition accessibility (*I*_1Ts_), log-transformed historical circulation count (ln(1 + *n*_hist_), where *n*_hist_ denotes the number of viable genomes carrying that exact substitution in the prior surveillance window: 2000–2022 when training on 2000–2022 → 2023–2024, 2000–2024 when evaluating held-out 2025–2026 emergence, and 2000–2026 when generating prospective 2026–2027 watchlists), historical site variability (*v*_site_, the number of distinct non-consensus amino acids observed at that site in the same prior window), and an antigenic-site indicator (*I*_Ag_ = 1 for canonical antigenic sites and p27: residues 27–45, 62–69, 110– 136, 196–212, 254–277, 305–310, 380–400, and 422–471). Features were standardised on the training period and fitted via L2-regularised iteratively reweighted least-squares logistic regression (λ = 5.0, unpenalised intercept, up to 25 Newton–Raphson iterations, stopping tolerance ‖Δθ‖_2_ < 10^−7^). Three nested ablations were evaluated on held-out 2025–2026 data (both across all mutations and restricted to de-novo or rare mutations with *n*_hist_ < 5 in 2000–2024): DMS-only (first three features), zero-history DMS + Codon (first five features), and Full (all eight features).

For RSV-B Site Ø escape-mutation prioritisation (472 candidate substitutions across the 25 Site Ø residues), predicted IgG fold-change FC_IgG_ was evaluated on the fixed B.D.E.1 S211N backbone (background Fab escape shift Δ*e*_bg_ = 0.26) and, for prospective second-hit epistatic screening, on the B.D.E.1 + R209Q backbone (Δ*e*_bg_ = 0.26 + 1.1125 = 1.3725). Because very few RSV-B Site Ø escape substitutions had occurred prior to 2025 (and only 10 realised in 2025–2026), fitting regression weights specifically to Site Ø breakthroughs would risk severe overfitting. Instead, we specified a fixed, a priori mechanistic priority index without fitting to Site Ø outcomes ^41^:

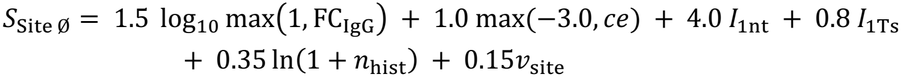

where the fixed weights encode an explicit mechanistic hierarchy on each feature’s natural scale: a dominant accessibility bonus (4.0 on *I*_1nt_ ) ensures single-nucleotide mutations rank strictly above multi-nucleotide substitutions requiring multiple concurrent nucleotide changes; a modest secondary bonus (0.8 on *I*_1Ts_) reflects higher RNA-virus transition rates; escape magnitude (1.5 per order-of-magnitude IgG IC_50_ shift, spanning roughly 0–3.2) and functional viability (1.0 on *ce*, floored at −3.0 so lethal mutations cannot be rescued by large escape alone) balance neutralisation loss against fitness; and minor tie-breaking weights on prior circulation (0.35 on ln(1 + *n*_hist_)) and site variability (0.15 on *v*_site_) remain deliberately subdominant so previously unseen 1-nt escape candidates still surface near the top. Evaluated on held-out 2025–2026 Site Ø breakthroughs (≥ 1 genome with FC_IgG_ ≥ 5 ×; n = 10 positives), the zero-history ablation omitting both *n*_hist_ and *v*_site_ achieved virtually identical discrimination to the full index (AUROC 0.975 vs 0.977, compared with 0.937 without codon constraints), confirming that ranking consistency is driven by biophysical escape, viability, and 1-nt accessibility rather than fitted historical weights; because predicted IgG fold-change enters both the priority score and the ≥ 5× outcome threshold, this metric reflects biophysical-genetic prioritisation consistency rather than independent clinical resistance validation.

Because these numerical weights were prespecified heuristically rather than statistically estimated, we further verified robustness in sensitivity analyses across all 472 Site Ø candidates: a completely unweighted standardised z-score sum of escape, cell-entry fitness, and 1-nt accessibility (with zero historical information and zero tuned weights) achieved AUROC 0.971 (7/10 in Top 20), and 1,000 random 0.5×–2.0× weight perturbations yielded median AUROC 0.975 (range 0.938–0.988; median Top-20 recall 7/10). For the prospective 2026–2027 clesrovimab Site IV watchlist (residues 422–471; background Fab escape delta 0.00 for RSV-A and 0.07 for RSV-B), viable candidates (*ce* ≥ −1.5) with clesrovimab Fab escape Δ*e*_cles−Fab_≥ 0.8 or predicted IgG fold-change FC_IgG,Cles_ ≥ 1.5 × were ranked using the same fixed index with an additional +0.6Δ*e*_cles−Fab_ tie-breaking term so substitutions with measurable monovalent affinity loss remain ordered even where bivalent avidity compresses FC_IgG,Cles_ near 1.0× (**Table S8**).

### S7.3 Module 3: Escape-risk stratification and illustrative 2026–2028 conditional replicator scenarios

In the calendar split (training ≤ 2024, n = 11,703; held-out test 2025–2026, n = 7,058), a univariate Binomial logistic regression of viable RSV-B escape (≥ 10× and ≥ 50×) on country–season infant nirsevimab coverage (*x*_*C,i*_ = C_*i*_/10, expressing the matched infant nirsevimab coverage percentage for genome i in +10% increments) was evaluated via sequence-level AUROC, expected versus observed event counts, country-level Pearson *r* (countries with *n* ≥ 20), and Brier skill score ^42^. For prospective 2026–2027 Hong Kong and country surveillance benchmarks (0–95% coverage), the model was refitted on 2021–2026 data with asymptotic Wald 95% confidence intervals derived from the observed Fisher information covariance matrix 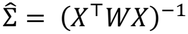, where 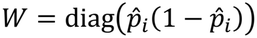 and 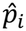 is the fitted probability for genome *i*.

On the GISAID known-age coverage cohort (training ≤ 2024, n = 3,696 [14 ≥ 10×, 10 ≥ 50×]; held-out test 2025–2026, n = 2,362 [10 ≥ 10×, 5 ≥ 50×]), three temporally split Binomial logistic models were compared for genome *i* (where *p*_*i*_ is the escape probability, *x*_*C,i*_ = C_*i*_/10 is the matched country–season infant nirsevimab coverage per +10% increment, and *I*_<2y,i_ ∈ {0, 1} indicates patient age < 2 years): M3a country coverage alone (logit(*p*_*i*_) = β_0_ + β_1_*x*_C,*i*_), M3b additive coverage plus paediatric age indicator (logit(*p*_*i*_) = β_0_ + β_1_*x*_*C,i*_ + β_2_*I*_<2y,i_, fitted with a small ridge penalty 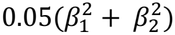 on the slope coefficients to prevent complete separation, an alternative to Firth penalised likelihood ^43^), and M3c effective host exposure (logit(*p*_*i*_) = β_0_ + β_1_*x*_*C,i*_*I*_<2y,i_, setting effective coverage to zero for individuals aged ≥ 2 years). The full-cohort LRT for adding *I*_<2y,i_ on top of *x*_*C,i*_ used minimal ridge stabilisation 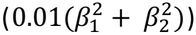 evaluated on the unpenalised log-likelihood; this full-cohort model-comparison LRT is reported separately and is not a test of the held-out 2025–2026 AUROC difference (which rests on 10 ≥ 10× and 5 ≥ 50× held-out events).

Finally, illustrative 2026–2028 conditional replicator scenarios (plotted through 2028 in **Figure 5D** in the main text) projected hypothetical escape prevalence *f*_*esc*_(*t*) at calendar year *t* ∈ [2026, 2028] under the closed-form two-allele continuous-time logistic replicator, explicitly conditional on an escape lineage acquiring sustained onward community transmission:

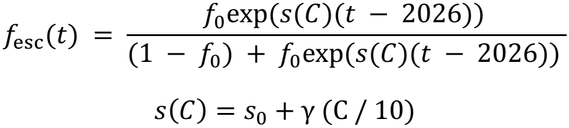

where *f*_0_ ∈ {0.0050 (T1), 0.0005 (Hong Kong)} is the 2026 baseline escape prevalence, *C* ∈ {0, 50, 90} is infant nirsevimab coverage (%), and *s*(*C*) is the annual net selection rate. Here *f*_0_ is anchored to observed Tier 1 post-2023 ≥ 10× escape prevalence (0.0050, versus 0.45% observed) or an assumed rare-seeding threshold for Hong Kong (0.0005, because observed Hong Kong prevalence is 0% and a deterministic replicator starting at zero remains zero), and *C* ∈ {0, 50, 90} represents benchmark policy coverage scenarios. Because sustained community transmission of Site Ø escape lineages has not yet been observed, the net community selection parameters cannot be empirically estimated and were prespecified for scenario exploration: *s*_0_ = −0.25 yr^−1^ represents an assumed mild baseline transmission disadvantage in the absence of mAb selection, and *γ* = 0.20 yr^−1^ per +10% coverage (sensitivity band *γ* ∈ [0.12, 0.30]) represents an assumed community-transmission selection range spanning roughly 35–87% of the empirical post-2023 univariate hospital-surveillance GLM coverage slope 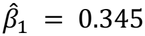for ≥ 50× escape; **Table S9**).

### Section S8. Software environment and reproducibility guide

All computational analyses, statistical tests, and publication figures were implemented in pure base MATLAB (verified on R2026b with no commercial toolboxes required) using a fixed Mersenne Twister random seed (`rng(20261220, ‘twister’)`). All analysis scripts and companion summary outputs are archived in the study GitHub repository: https://github.com/kathyleung/2026_12_23_RSV_polymorphism

1. **Full end-to-end embargo-free pipeline:** run `main_rsv_polymorphism.m` from the repository code folder (executes the full sequence-curation, biophysical-calibration, dose–response, effectiveness-matching, F–G co-evolution, and escape-risk evaluation workflow with `excludeGisaidEmbargo = true` and `embargoCutoffDate = ‘2027-01-01’`).
2. **Fast figure and table regeneration from saved results:** run `run_all_figures_and_tables.m` to re-render all consolidated 300-DPI Main Figures 1–5 and Supplementary Figures S1–S6 and regenerate all summary tables from saved `“.mat”` analysis outputs.
3. **Companion supplementary data files:** All consolidated supplementary datasets are provided in the 15-sheet workbook Supplementary_Data.xlsx (including country-level jackknife sensitivity and sampling-strategy audit tabs generated by analyze_sensitivity_clustering_sampling.m), with underlying machine-readable CSV/TXT outputs archived alongside the code repository across five thematic sets:
  - *curation and embargo audit* qc_and_dataset_summary.csv gisaid_embargo_exclusion_audit.csv open_vs_gisaid_deduplication_summary.csv gisaid_non_embargo_epi_isl_accessions.txt
  - *patient-age stratification and extreme breakthroughs* rsvb_extreme_ge50x_with_patient_meta.csv patient_age_2x2_rollout_fisher.csv patient_age_4bracket_gradient_T1.csv patient_age_module3_oos_upgrade.csv
  - *immunisation coverage and dose–response* rsv_immunization_coverage_by_country_season.csv coverage_doseresponse_strata.csv coverage_doseresponse_glm_tests.csv
  - *real-world effectiveness and breakthrough-enrichment* rsv_realworld_ve_by_country_season.csv ve_genomic_matched_studies.csv ve_genomic_association_tests.csv ve_biophysical_sieve_curve.csv
  - *escape-risk evaluation and watchlists* pred_module1_clade_ablation_metrics.csv pred_module2_mutation_metrics.csv pred_module3_breakthrough_metrics.csv forecast_2026_2027_nirsevimab_site0_watchlist.csv forecast_2026_2027_clesrovimab_site4_watchlist.csv forecast_2026_2027_country_risk_dashboard.csv)

**Table S1.** Sequence curation, GISAID embargo filtering, QC, deduplication, and paired F+G counts (2000–2026)

| **Subtype** | **Source** | **Raw records** | **Any embargo tag** | **Active embargo excluded** | **Retained post-embargo** | **QC-passing F** | **Cross-DB duplicates removed (Rule 1 / Rule 2)** | **Final unique F genomes** | **Paired F+G genomes** |
|---|---|---|---|---|---|---|---|---|---|
| **RSV-A** | Pathoplexus/INSDC | 39,479 | — | — | 39,479 | 18,668 | — | 18,668 | — |
| **RSV-A** | GISAID EpiRSV | 22,202 | 1,074 | 284 | 21,918 | 21,626 | 9,264 (9,250 / 14) | 12,362 | — |
| **RSV-A total** | Merged | 61,681 | 1,074 | 284 | 61,397 | 40,294 | 9,264 | 31,030 | 25,213 |
| **RSV-B** | Pathoplexus/INSDC | 29,707 | — | — | 29,707 | 16,025 | — | 16,025 | — |
| **RSV-B** | GISAID EpiRSV | 23,096 | 584 | 114 | 22,982 | 22,807 | 8,773 (8,725 / 48) | 14,034 | — |
| **RSV-B total** | Merged | 52,803 | 584 | 114 | 52,689 | 38,832 | 8,773 | 30,059 | 23,889 |
| **Grand total** | All RSV | 114,484 | 1,658 | 398 | 114,086 | 79,126 | 18,037 (17,975 / 62) | 61,089 | 49,102 |

**Table S2.** Calibrated equilibrium mass-action bivalent-IgG model parameters.

| **Parameter** | **Nirsevimab<br>(Site Ø)** | **Clesrovimab<br>(Site IV)** | **Estimation method** |
|---|---|---|---|
| **Baseline RSV-A Fab *K*<sub>*D*,*a*,*A*</sub> (nM)** | 0.0283 | 0.0383 | Geometric mean of wild-type RSV-A Fab assays |
| **Baseline RSV-B Fab *K*<sub>*D*,*a*,*B*</sub> (nM)** | 2.747 | 0.0464 | Geometric mean of wild-type RSV-B Fab assays |
| **Subtype affinity ratio (*K*<sub>*D*,*a*,*B*</sub>/*K*<sub>*D*,*a*,*A*</sub>)** | 97.1× | 1.21× | Derived ratio |
| **DMS-to-Fab slope *α*<sub>*a*</sub> (log<sub>10</sub> FC per DMS unit)** | 0.722 | 0.859 | Zero-intercept OLS on uncensored point mutants |
| **Effective bivalent concentration *c*<sub>eff,*a*</sub> (nM)** | 14,626.9 | 21,430.3 | Nelder–Mead least squares on uncensored Fab–IgG pairs |
| **Viral epitope concentration *v*<sub>total,*a*</sub> (nM)** | 0.0468 | 0.0164 | Nelder–Mead least squares (tight-binding floor *v*<sub>total,*a*</sub>/2) |
| **Calibration uncensored pairs (n)** | 37 | 13 | Point mutants + circulating strains<sup>9</sup> |
| **Calibration log<sub>10</sub> IC<sub>50,IgG</sub> Pearson r / RMSE** | 0.750 / 0.539 | 0.954 / 0.261 | Observed vs predicted uncensored pairs |

**Table S3a.** Countries included in the hemisphere-aware 2021–2026 immunisation coverage panel, matched viable RSV-B genomes, and primary data sources (31 countries; 30 in the post-2023 era)

| **Country** | **Tier** | **Hemi.** | **Post-2023 nirsevimab** | **Post-2023 maternal vaccination** | **Post-2023 older-adult vaccination** | **RSV-B 2021–2026** | **RSV-B post-2023** | **Post-2023 ≥10×/≥50×** | **Primary data source(s)** |
|---|---|---|---|---|---|---|---|---|---|
| **USA** | Tier 1 | NH | 19–48% | 10–27% | 24–41% | 5,472 | 4,858 | 15 / 7 | CDC RSVVaxView / MMWR<sup>21,44</sup> |
| **Spain** | Tier 1 | NH | 90–93% | 0% | 1–3% | 2,368 | 1,780 | 9 / 7 | Spain MoH (SIVAMIN) / NIRSE-GAL<sup>45</sup> |
| **France** | Tier 1 | NH | 80–85% | 0–12% | 0–8% | 1,944 | 1,647 | 14 / 10 | Santé publique France / EPI-PHARE<sup>46</sup> |
| **Ireland** | Tier 1 | NH | 0–85% | 0% | 0–3% | 374 | 280 | 1 / 1 | HSE HPSC Pathfinder<sup>47</sup> |
| **Chile** | Tier 1 | SH | 94% | 0% | 0% | 258 | 258 | 3 / 3 | Chile MINSAL / NIRSE-CL<sup>48</sup> |
| **Canada** | Tier 1 | NH | 5–55% | 5–10% | 8–20% | 237 | 159 | 0 / 0 | PHO / INSPQ / SPRINT-KIDS<sup>49</sup> |
| **Switzerland** | Tier 1 | NH | 0–70% | 0–5% | 1–8% | 100 | 71 | 0 / 0 | RSV EpiCH network<sup>50</sup> |
| **Italy** | Tier 1 | NH | 2–80% | 0–3% | 0–3% | 230 | 58 | 0 / 0 | Valle d'Aosta / Piedmont (Piemonitorab)<sup>51</sup> |
| **Austria** | Tier 1 | NH | 0–60% | 0–12% | 2–8% | 61 | 53 | 1 / 0 | Austria BMSGPK / NIG<sup>52</sup> |
| **Portugal** | Tier 1 | NH | 2–86% | 0% | 0–3% | 92 | 52 | 0 / 0 | Portugal DGS Norma 005/2024<sup>53</sup> |
| **Germany** | Tier 1 | NH | 2–65% | 0–5% | 2–10% | 137 | 18 | 0 / 0 | Germany STIKO / RKI<sup>54</sup> |
| **Belgium** | Tier 1 | NH | 0–70% | 0–12% | 2–8% | 17 | 14 | 1 / 0 | Sciensano / BAoP<sup>55</sup> |
| **United Kingdom** | Tier 2 | NH | 0% | 0–63% | 0–66% | 3,353 | 2,473 | 0 / 0 | UKHSA RSV coverage reports<sup>56</sup> |
| **Australia** | Tier 2 | SH | 18–22% | 2–58% | 5–12% | 1,268 | 593 | 1 / 0 | WA/QLD; NCIRS NIP RSV-MIPP<sup>57</sup> |
| **Norway** | Tier 2 | NH | 0% | 0–2% | 1–3% | 156 | 156 | 0 / 0 | Norway NIPH / VIEW-hub<sup>58</sup> |
| **New Zealand\*** | Tier 2 | SH | 0% | 0–2% | 1–2% | 207 | 0 | 0 / 0 | NZ Pharmac / VIEW-hub<sup>58</sup> |
| **Laos** | Tier 3 | NH | 0% | 0% | 0% | 221 | 219 | 2 / 0 | WHO / IVAC VIEW-hub<sup>58</sup> |
| **China†** | Tier 3 | NH | 0–2% | 0% | 0% | 152 | 94 | 0 / 0 | HK CHP SCVPD / VIEW-hub<sup>22,58</sup> |
| **Philippines** | Tier 3 | NH | 0% | 0% | 0% | 76 | 47 | 0 / 0 | WHO / IVAC VIEW-hub<sup>58</sup> |
| **Bangladesh** | Tier 3 | NH | 0% | 0% | 0% | 58 | 21 | 0 / 0 | WHO / IVAC VIEW-hub<sup>58</sup> |
| **South Africa** | Tier 4 | SH | 0% | 0% | 0% | 802 | 688 | 1 / 0 | WHO / IVAC VIEW-hub<sup>58</sup> |
| **Brazil** | Tier 4 | SH | 0–5% | 0–10% | 0% | 187 | 150 | 0 / 0 | WHO VIEW-hub; CONITEC<sup>58,59</sup> |
| **Argentina** | Tier 4 | SH | 0% | 55–58% | 0% | 130 | 120 | 0 / 0 | Argentina MoH / BERNI<sup>60</sup> |
| **Peru** | Tier 4 | SH | 0% | 0% | 0% | 129 | 108 | 0 / 0 | WHO / IVAC VIEW-hub<sup>58</sup> |
| **Côte d'Ivoire** | Tier 4 | NH | 0% | 0% | 0% | 60 | 55 | 0 / 0 | WHO / IVAC VIEW-hub<sup>58</sup> |
| **Kenya** | Tier 4 | NH | 0% | 0% | 0% | 72 | 53 | 0 / 0 | WHO / IVAC VIEW-hub<sup>58</sup> |
| **Senegal** | Tier 4 | NH | 0% | 0% | 0% | 62 | 37 | 0 / 0 | WHO / IVAC VIEW-hub<sup>58</sup> |
| **Mexico** | 0% | NH | 0% | 0% | 0% | 214 | 195 | 0 / 0 | WHO / IVAC VIEW-hub<sup>58</sup> |
| **Russia** | 0% | NH | 0% | 0% | 0% | 149 | 145 | 0 / 0 | WHO / IVAC VIEW-hub<sup>58</sup> |
| **Ukraine** | 0% | NH | 0% | 0% | 0% | 125 | 125 | 0 / 0 | WHO / IVAC VIEW-hub<sup>58</sup> |
| **Costa Rica** | 0% | NH | 0% | 0% | 0% | 50 | 50 | 0 / 0 | WHO / IVAC VIEW-hub<sup>58</sup> |
| **Total** | — | 24 NH / 7 SH | — | — | — | 18,761 | 14,577 | 48 / 28 | See above. |

*Note: NH = Northern Hemisphere (post-rollout seasons 2023–24 to 2025–26); SH = Southern Hemisphere (2024–2026). Coverage ranges show minimum–maximum estimated uptake across post-rollout seasons (all 146 country–season rows and citations in Supplementary\_Data.xlsx, sheet Table\_S3a\_Coverage\_31Countries). Where finalised 2025–2026 national registries were unavailable or programmes were rolled out subnationally (including Canada, Australia 2024, Italy, Germany, Switzerland, and Austria), provisional continuation or birth-weighted published estimates were used (data\_confidence = published\_estimate in Supplementary\_Data.xlsx). \*New Zealand contributed 207 pre-rollout (2022) RSV-B genomes and 0 post-2023 matched genomes. †Includes Chinese mainland and Hong Kong SAR records (self-pay private infant nirsevimab ≤2%; no universal public programme). Comparator (0%) = zero-uptake countries outside Tiers 1–4 included in the quantitative coverage–escape panel.*

**Table S3b.** Genome-level binomial logistic regression models for viable RSV-B escape across 31 countries (30 post-2023; country-level Firth/jackknife sensitivity in Supplementary_Data.xlsx, Tables S3c–d)

| **Period** | **Model** | **Predictor<br>(per +10% uptake)** | **Outcome** | **n** | **Events** | $\hat{\beta}_j$ | **OR per +10%** | **LRT χ<sub>1</sub><sup>2</sup>** | **LRT *p*-value** |
|---|---|---|---|---|---|---|---|---|---|
| **2021–2026** | Univariate | Infant nirsevimab | FC<sub>IgG</sub> ≥ 50 × | 18,761 | 28 | 0.381 | 1.46 | 45.87 | <0.01 |
| **2021–2026** | Univariate | Infant nirsevimab | FC<sub>IgG</sub> ≥ 10 × | 18,761 | 51 | 0.231 | 1.26 | 38.07 | <0.01 |
| **Post-2023** | Univariate | Infant nirsevimab | FC<sub>IgG</sub> ≥ 50 × | 14,577 | 28 | 0.345 | 1.41 | 33.54 | <0.01 |
| **Post-2023** | Univariate | Infant nirsevimab | FC<sub>IgG</sub> ≥ 10 × | 14,577 | 48 | 0.218 | 1.24 | 28.05 | <0.01 |
| **Post-2023** | Joint adjusted | Infant nirsevimab | FC<sub>IgG</sub> ≥ 50 × | 14,577 | 28 | 0.392 | 1.48 | 28.13 | <0.01 |
| **Post-2023** | Joint adjusted | Maternal Abrysvo | FC<sub>IgG</sub> ≥ 50 × | 14,577 | 28 | 0.137 | 1.15 | 0.41 | 0.522 |
| **Post-2023** | Joint adjusted | Infant nirsevimab | FC<sub>IgG</sub> ≥ 10 × | 14,577 | 48 | 0.227 | 1.25 | 23.62 | <0.01 |
| **Post-2023** | Joint adjusted | Maternal Abrysvo | FC<sub>IgG</sub> ≥ 10 × | 14,577 | 48 | 0.034 | 1.03 | 0.09 | 0.767 |

**Table S4.**
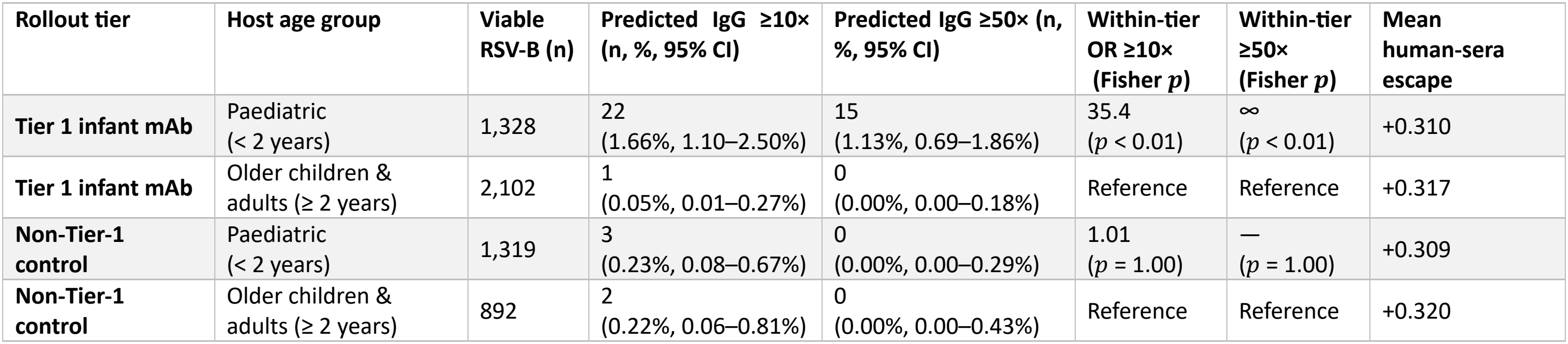
Age-stratified surveillance comparison of predicted RSV-B nirsevimab escape in GISAID known-age genomes. Table S4a. The 2 × 2 age-stratified surveillance comparison by rollout tier (n = 5,641 post-2023 viable RSV-B genomes classified as < 2 vs ≥ 2 years; Tier 1 × age interaction at ≥ 10×: ROR 34.9, interaction LRT *p* < 0.01)

| **Rollout tier** | **Host age group** | **Viable RSV-B (n)** | **Predicted IgG ≥10× (n, %, 95% CI)** | **Predicted IgG ≥50× (n, %, 95% CI)** | **Within-tier OR ≥10×<br>(Fisher *p*)** | **Within-tier ≥50× (Fisher *p*)** | **Mean human-sera escape** |
|---|---|---|---|---|---|---|---|
| **Tier 1 infant mAb** | Paediatric<br>(< 2 years) | 1,328 | 22<br>(1.66%, 1.10–2.50%) | 15<br>(1.13%, 0.69–1.86%) | 35.4<br>(*p* < 0.01) | ∞<br>(*p* < 0.01) | +0.310 |
| **Tier 1 infant mAb** | Older children & adults (≥ 2 years) | 2,102 | 1<br>(0.05%, 0.01–0.27%) | 0<br>(0.00%, 0.00–0.18%) | Reference | Reference | +0.317 |
| **Non-Tier-1 control** | Paediatric<br>(< 2 years) | 1,319 | 3<br>(0.23%, 0.08–0.67%) | 0<br>(0.00%, 0.00–0.29%) | 1.01<br>(*p* = 1.00) | —<br>(*p* = 1.00) | +0.309 |
| **Non-Tier-1 control** | Older children & adults (≥ 2 years) | 892 | 2<br>(0.22%, 0.06–0.81%) | 0<br>(0.00%, 0.00–0.43%) | Reference | Reference | +0.320 |

**Table S4b.**
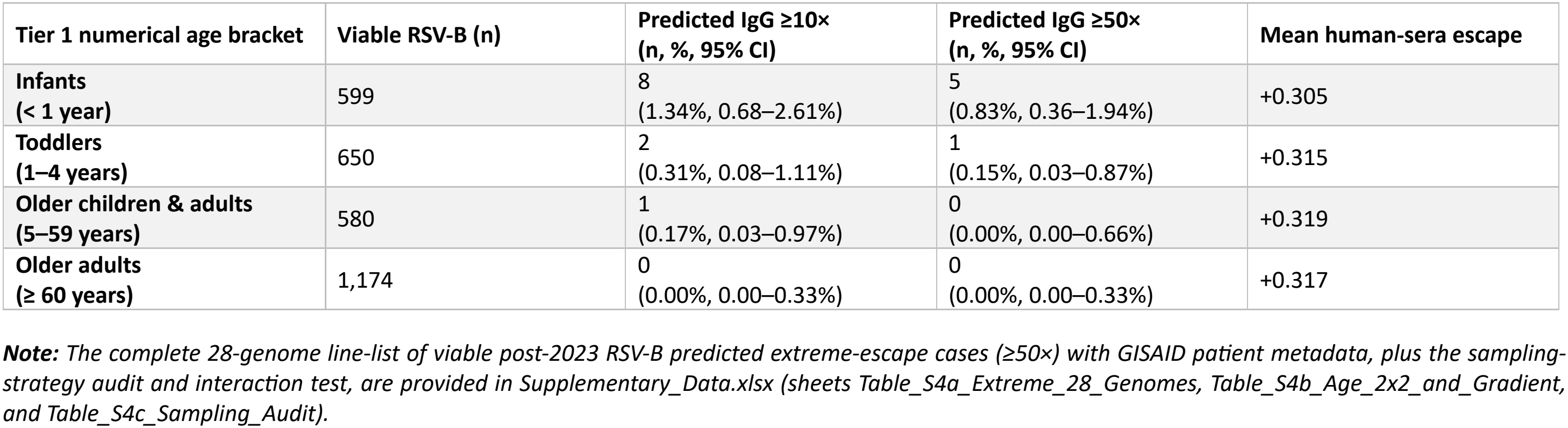
Four-bracket exact numerical age gradient inside Tier 1 infant-nirsevimab countries (n = 3,003; excludes 427 French categorical “<2” records, including nine of 15 known-age ≥ 50× cases)

**Table S5.** Twenty-six published 2023–2026 real-world hospitalisation effectiveness estimates matched to country–season genomics

| **Modality** | **Country** | **Season** | **Effectiveness (95% CI)** | **No.** | **RSV-B Share** | **RSV-B ≥10×** | **Human-sera Escape** | **Study / Reference** |
|---|---|---|---|---|---|---|---|---|
| **Infant mAb** | USA | 2023–2024 | 90.0% (75.0–96.0) | 3,326 | 66.8% | 0.18% | +0.26 | CDC NVSN<sup>61</sup> |
| **Infant mAb** | USA | 2024–2025 | 77.0% (74.0–79.0) | 4,500 | 37.2% | 0.30% | +0.15 | US EHR Cohort (Pelletier)<sup>25</sup> |
| **Infant mAb** | USA | 2024–2025 | 77.0% (61.0–87.0) | 4,500 | 37.2% | 0.30% | +0.15 | CDC VISION / NVSN<sup>62</sup> |
| **Infant mAb** | Spain | 2023–2024 | 82.0% (65.6–90.2) | 1,072 | 48.1% | 0.19% | +0.21 | NIRSE-GAL<sup>45</sup> |
| **Infant mAb** | Spain | 2023–2024 | 87.6% (82.1–91.4) | 1,072 | 48.1% | 0.19% | +0.21 | Catalonia cohort (Coma)<sup>63</sup> |
| **Infant mAb** | Spain | 2024–2025 | 65.5% (45.2–78.3) | 1,485 | 44.8% | 0.75% | +0.14 | SiVIRA National (Campos-Mena)<sup>64</sup> |
| **Infant mAb** | France | 2023–2024 | 65.0% (61.0–69.0) | 1,255 | 17.1% | 0.47% | +0.13 | SNDS / EPI-PHARE<sup>65</sup> |
| **Infant mAb** | France | 2023–2024 | 83.0% (73.4–89.2) | 1,255 | 17.1% | 0.47% | +0.13 | ENVIE Study Group<sup>66</sup> |
| **Infant mAb** | France | 2024–2025 | 84.9% (80.0–88.6) | 1,846 | 65.1% | 1.08% | +0.23 | OVNI Network (Furgier)<sup>67</sup> |
| **Infant mAb** | Chile | 2024 | 76.4% (72.6–79.7) | 302 | 61.6% | 1.61% | +0.22 | NIRSE-CL<sup>48</sup> |
| **Infant mAb** | Ireland | 2024–2025 | 90.7% (80.7–95.8) | 206 | 48.5% | 0.00% | +0.20 | All-Island ROI (Treston)<sup>68</sup> |
| **Infant mAb** | Portugal | 2023–2024 | 94.6% (72.6–98.9) | 69 | 10.1% | 0.00% | +0.10 | Madeira cohort (Afonso)<sup>69</sup> |
| **Infant mAb** | Portugal | 2024–2025 | 78.5% (59.3–89.0) | 83 | 54.2% | 0.00% | +0.16 | VigiRSV Network (Gaio)<sup>70</sup> |
| **Infant mAb** | Australia | 2024 | 88.2% (73.5–94.7) | 454 | 40.5% | 0.00% | +0.19 | Western Australia REVIVE<sup>71</sup> |
| **Infant mAb** | Italy | 2024–2025 | 78.3% (69.6–84.5) | 80 | 20.0% | 0.00% | +0.19 | SIN Multicentre (Auriti)<sup>72</sup> |
| **Maternal vaccine** | Argentina | 2024 | 71.3% (53.3–82.3) | 138 | 87.0% | 0.00% | +0.27 | BERNI study<sup>60</sup> |
| **Maternal vaccine** | UK | 2024–2025 | 72.0% (48.0–86.0) | 755 | 94.8% | 0.00% | +0.31 | England & Scotland PERUKI (>14 d)<sup>73</sup> |
| **Maternal vaccine** | UK | 2024–2025 | 83.9% (41.5–96.6) | 755 | 94.8% | 0.00% | +0.31 | Northern Ireland All-Island (Treston)<sup>68</sup> |
| **Maternal vaccine** | USA | 2024–2025 | 82.0% (54.0–93.0) | 4,500 | 37.2% | 0.30% | +0.15 | CDC VISION / NVSN Maternal<sup>62</sup> |
| **Maternal vaccine** | USA | 2024–2025 | 67.6% (33.2–85.4) | 4,500 | 37.2% | 0.30% | +0.15 | Western PA CASSATT (2023–25, ≤90 d)<sup>74</sup> |
| **Maternal vaccine** | Australia | 2025 | 77.8% (66.4–85.3) | 618 | 60.7% | 0.27% | +0.22 | STREETON study (0–6 m)<sup>75</sup> |
| **Older-adult vaccine** | USA | 2023–2024 | 75.0% (50.0–87.0) | 3,326 | 66.8% | 0.18% | +0.26 | CDC IVY (2023–24)<sup>76</sup> |
| **Older-adult vaccine** | USA | 2023–2024 | 80.0% (71.0–85.0) | 3,326 | 66.8% | 0.18% | +0.26 | CDC VISION (2023–24)<sup>77</sup> |
| **Older-adult vaccine** | USA | 2024–2025 | 58.0% (45.0–68.0) | 4,500 | 37.2% | 0.30% | +0.15 | CDC IVY (2-season 2023–25)<sup>78</sup> |
| **Older-adult vaccine** | USA | 2024–2025 | 61.0% (56.0–66.0) | 4,500 | 37.2% | 0.30% | +0.15 | CDC VISION (2-season 2023–25)<sup>79</sup> |
| **Older-adult vaccine** | UK | 2024–2025 | 82.3% (70.6–90.0) | 755 | 94.8% | 0.00% | +0.31 | UKHSA HARISS (75–79 y)<sup>80</sup> |

***Note:*** *Full study citations, endpoints, descriptive correlations, and breakthrough-enrichment model values (E0 = 85%) are provided in Supplementary\_Data.xlsx (sheets Table\_S5a\_26\_Effectiveness and Table\_S5b\_Eff\_Corr\_Enrichment). The season shown is the matched genomic season; US two-season cumulative older-adult estimates (2023–25) and US maternal CASSATT (2023–25) share the US 2024–25 genomic summary, and rows sharing a country–season are not independent genomic contrasts.*

**Table S6.** Eleven clade-level features used in Module 1 Ridge and replicator models

| **#** | **Feature** | **Definition** | **Included in Ridge M1 / M2 / M3** | **Included in damped replicator (RSV-A / RSV-B)** |
|---|---|---|---|---|
| **1** | Baseline logit share | Laplace-smoothed starting log-odds share η<sub>*r*,*c*,*t*</sub> (frequency saturation damping) | M1, M2, M3 | Yes / Yes |
| **2** | F ectodomain divergence | Mean F ectodomain amino acid substitutions relative to subtype baseline | M1, M2, M3 | No / No |
| **3** | Polyclonal human-sera escape | Mean consensus-referenced human-sera DMS escape score | M1, M2, M3 | Yes / Yes |
| **4** | Minimum F cell-entry fitness | Mean minimum per-mutation DMS cell-entry score | M1, M2, M3 | No / No |
| **5** | Predicted nirsevimab IgG escape | Mean log<sub>10</sub> max(1, FC<sub>IgG</sub>) for nirsevimab | M1, M2, M3 | No / No |
| **6** | Full-length G divergence | Mean full-length G amino acid substitutions relative to subtype consensus | M2, M3 | No / No |
| **7** | G HVR2 divergence | Mean C-terminal HVR2 amino acid substitutions relative to consensus | M2, M3 | Yes / Yes |
| **8** | G N-linked glycosylation sites | Mean count of putative N-X-[S/T] (*X* ≠ *P*) glycosylation motifs | M2, M3 | Yes / Yes |
| **9** | Prior-year clade momentum | Prior-year logit growth η<sub>*r*,*c*,*t*</sub> − η<sub>*r*,*c*,*t*−1</sub> (set to 0 if N<sub>*r*,*t*−1</sub>< 15) | M3 | Yes / Yes |
| **10** | Regional infant nirsevimab coverage | Regional mean infant nirsevimab uptake proportion (0–1) | M3 | No / No |
| **11** | Nirsevimab selection interaction | Product of regional infant nirsevimab coverage and predicted nirsevimab IgG escape | M3 | No / Yes |

**Table S7.** Full 2000–2026 evolutionary attribution from the damped multinomial replicator (standardised 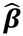 and descriptive drop-one penalised deviance changes Δ*D*; nominal within-subtype rank shown because capped block weights and L2 penalisation do not justify formal *χ*^2^ p-values)

| **Subtype** | **Feature** | **Standardised $\hat{\beta}$** | **Drop-one ΔD $\chi_1^2$** | **Within-subtype ΔD rank** | **Interpretation** |
|---|---|---|---|---|---|
| **RSV-A** | G HVR2 divergence (ancestral) | +0.170 | 73.58 | #2 | Primary positive antigenic driver |
| **RSV-A** | Polyclonal human-sera escape | −0.112 | 48.82 | #3 | No positive F-sera selection |
| **RSV-A** | G N-linked glycosylation sites | −0.059 | 8.28 | #5 | Weak negative effect after HVR2 |
| **RSV-A** | Prior-year clade momentum | −0.060 | 20.78 | #4 | Mild mean reversion |
| **RSV-A** | Baseline logit share | −0.210 | 226.13 | #1 | Strong frequency-dependent saturation |
| **RSV-B** | Polyclonal human-sera escape | +0.310 | 101.75 | #3 | Strong polyclonal F-sera drift |
| **RSV-B** | G HVR2 divergence (ancestral) | +0.143 | 20.15 | #4 | Coupled G HVR2 antigenic drift |
| **RSV-B** | G N-linked glycosylation sites | −0.024 | 0.75 | #6 | Null |
| **RSV-B** | Prior-year clade momentum | +0.288 | 315.16 | #1 | Persistent clonal wave dynamics |
| **RSV-B** | Nirsevimab selection interaction | +0.069 | 12.10 | #5 | Post-2023 nirsevimab selection |
| **RSV-B** | Baseline logit share | −0.184 | 106.91 | #2 | Frequency-dependent saturation |

**Table S8.**
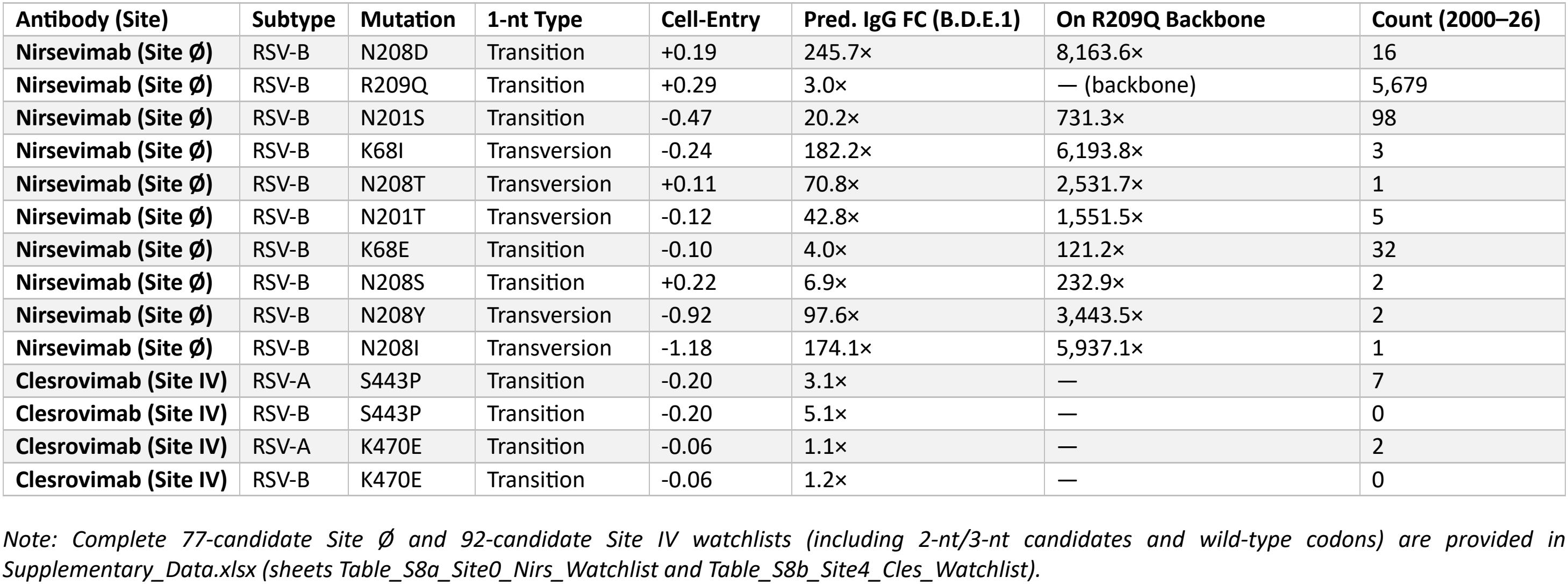
Top prospective 2026–2027 single-nucleotide accessible RSV-B Site Ø (nirsevimab) and Site IV (clesrovimab) watchlist candidates

**Table S9.** Baseline 2026–2027 country and Hong Kong surveillance risk benchmarks per 1,000 sequenced RSV-B cases

| **Country / scenario** | **Assumed infant nirsevimab coverage** | **Expected ≥ 10× per 1,000 (95% CI)** | **Expected ≥ 50× per 1,000 (95% CI)** |
|---|---|---|---|
| **Chile (Universal mAb)** | 94% | 8.4 (5.8–12.1) | 6.7 (4.3–10.4) |
| **Spain (Universal mAb)** | 93% | 8.2 (5.7–11.8) | 6.4 (4.1–9.9) |
| **Hong Kong scenario: 90% universal** | 90% | 7.7 (5.4–10.9) | 5.7 (3.8–8.7) |
| **Portugal (Universal mAb)** | 86% | 7.0 (5.0–9.7) | 4.9 (3.3–7.3) |
| **France / Ireland (Universal mAb)** | 85% | 6.8 (4.9–9.5) | 4.7 (3.2–7.0) |
| **Italy (National rollout)** | 80% | 6.1 (4.5–8.3) | 3.9 (2.7–5.7) |
| **Canada / Germany (Subnational / universal)** | 60% | 3.8 (2.9–5.1) | 1.8 (1.2–2.8) |
| **USA (Combined mAb / vaccine)** | 50% | 3.1 (2.3–4.1) | 1.3 (0.7–2.1) |
| **Hong Kong scenario: 50% rollout** | 50% | 3.1 (2.3–4.1) | 1.3 (0.7–2.1) |
| **Australia (Abrysvo + targeted mAb)** | 18% | 1.5 (0.9–2.2) | 0.4 (0.2–0.9) |
| **UK / Argentina (Abrysvo only)** | 0% | 1.0 (0.6–1.7) | 0.2 (0.1–0.6) |
| **Hong Kong current / Asia (~0% mAb)** | 0% | 1.0 (0.6–1.7) | 0.2 (0.1–0.6) |

*Note:* Complete held-out 2025–2026 validation metrics for Modules 1–3 are provided in Supplementary\_Data.xlsx (sheet Table\_S9b\_OOS\_Validation\_M1\_M3).

**Figure S1:**
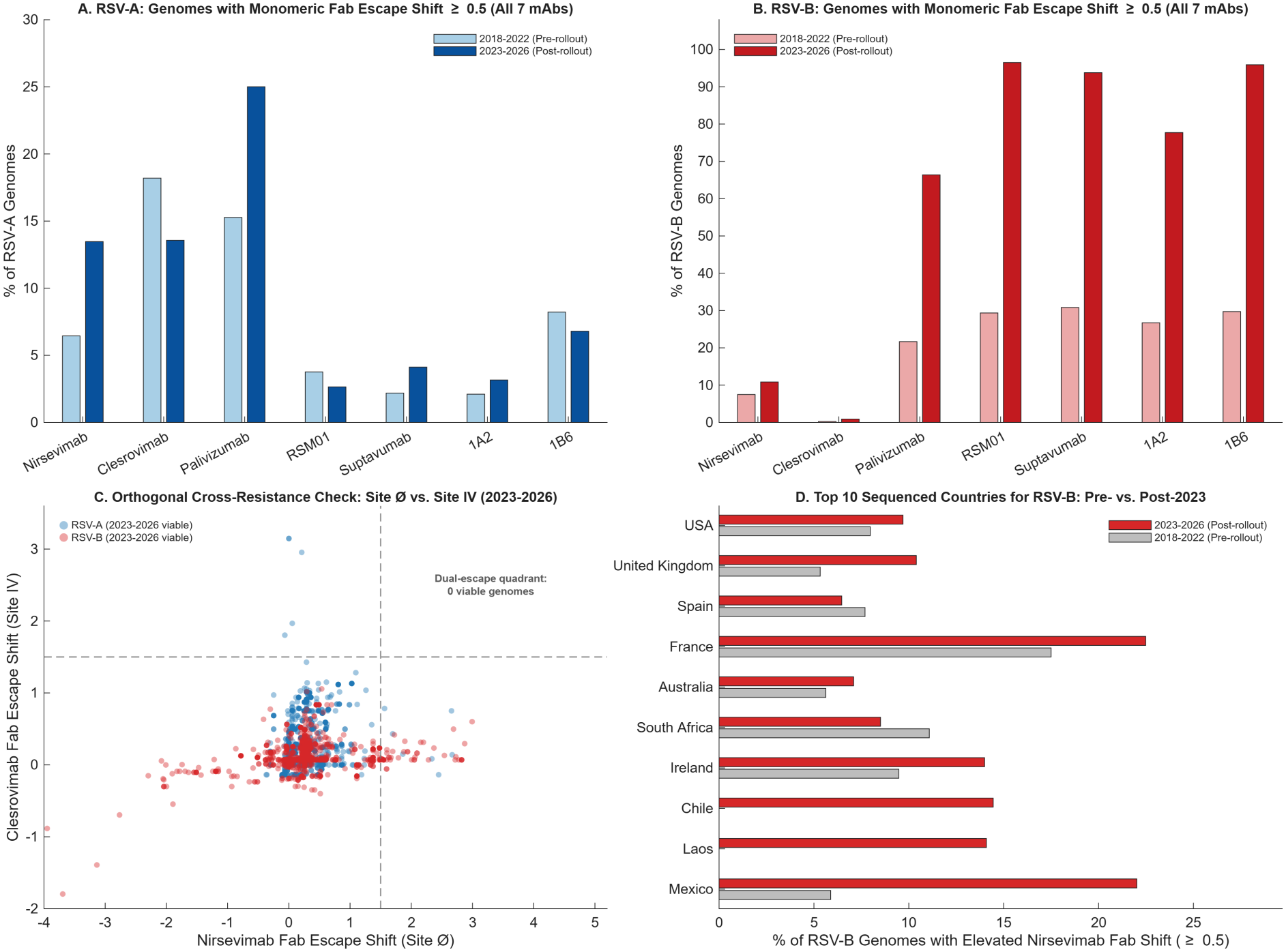
Global pre-rollout versus post-rollout monomeric Fab escape across seven F-protein monoclonal antibodies, orthogonal Site Ø versus Site IV cross-resistance, and top sequenced RSV-B countries. (A, B) Percentage of RSV-A (A) and RSV-B (B) genomes with monomeric Fab escape shift ≥ 0.5 relative to the 2018–2022 subtype consensus across seven F-protein monoclonal antibodies (nirsevimab, clesrovimab, palivizumab, RSM01, suptavumab, 1A2, and 1B6) during pre-rollout (2018–2022) versus post-rollout (2023–2026) surveillance. (C) Joint distribution of nirsevimab (Site Ø) and clesrovimab (Site IV) Fab escape shifts across 2023–2026 viable RSV-A and RSV-B genomes, confirming complete orthogonality with zero viable dual-escape genomes in the upper-right quadrant (both ≥ 1.5). (D) Percentage of RSV-B genomes with elevated nirsevimab Fab escape shift (≥ 0.5) pre-rollout (2018–2022) versus post-rollout (2023–2026) across the ten most densely sequenced countries.

**Figure S2:**
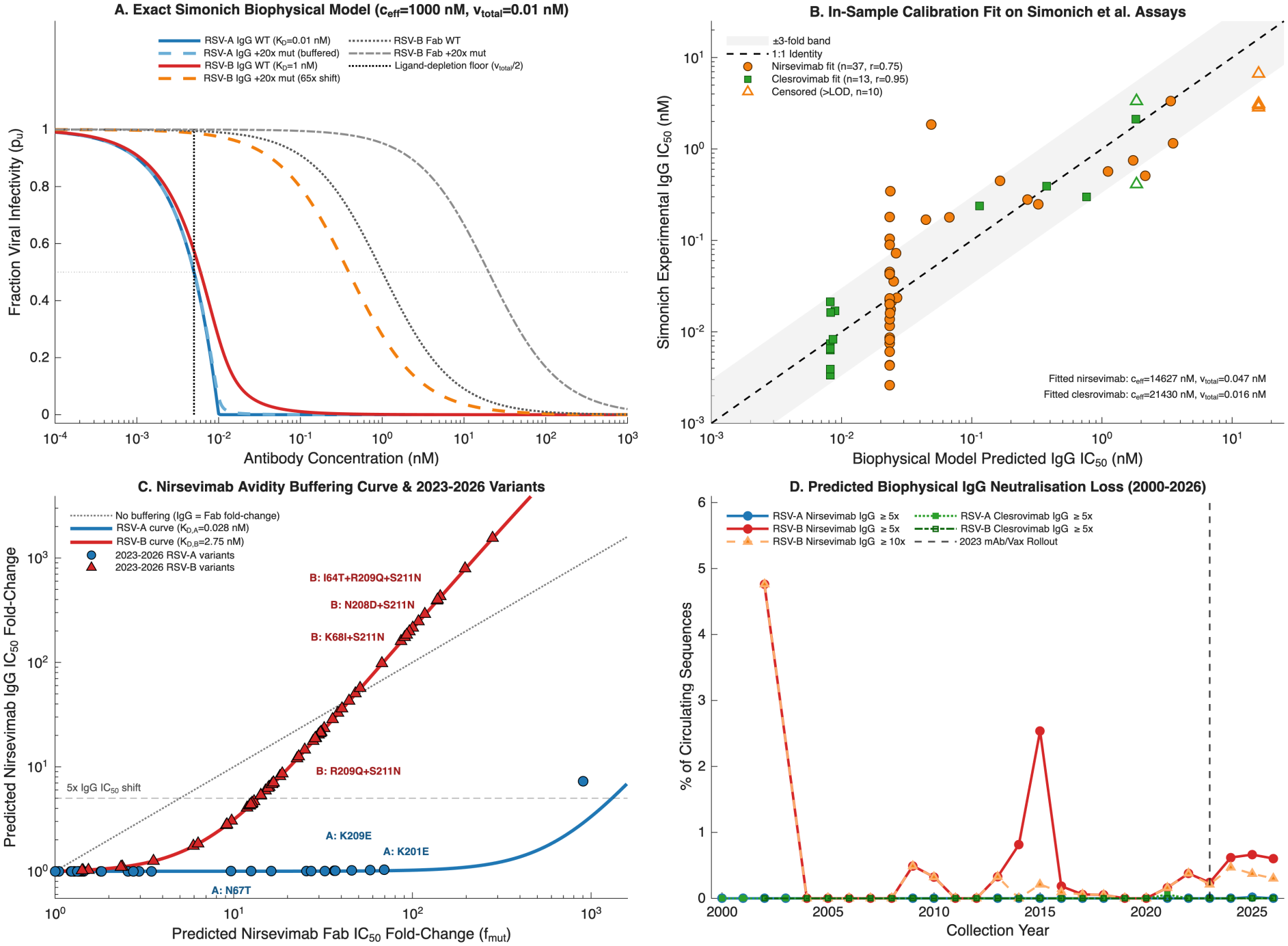
Equilibrium mass-action bivalent-IgG avidity calibration fit and 27-year global predicted IgG neutralisation loss. (A) Theoretical bivalent-IgG versus monomeric-Fab neutralisation curves under the equilibrium mass-action avidity and ligand-depletion model (*c*_eff_ = 1,000 nM, *v*_total_ = 0.01 nM), illustrating tight-binding buffering of a 20× monomeric Fab loss in RSV-A (*K*_*D*_ = 0.01 nM) versus a 65× IgG IC_50_ shift in RSV-B (*K*_*D*_ = 1 nM). (B) Predicted versus empirically measured IgG IC_50_ values from Simonich et al. across uncensored calibration pairs for nirsevimab (*n* = 37, *r* = 0.75) and clesrovimab (*n* = 13, *r* = 0.95), alongside censored above-limit-of-detection measurements (*n* = 10; shaded band denotes ±3-fold agreement). (C) Calibrated nirsevimab IgG IC_50_ fold-change versus monomeric Fab fold-change (*f*_mut_) for 2023–2026 RSV-A (*K*_*D,A*_ = 0.028 nM) and RSV-B (*K*_*D,B*_ = 2.75 nM) variants, highlighting emerging RSV-B escape haplotypes (R209Q + S211N, K68I + S211N, N208D + S211N, and I64T + R209Q + S211N). (D) Annual percentage of circulating RSV-A and RSV-B genomes exceeding predicted nirsevimab (≥ 5×, ≥ 10×) and clesrovimab (≥ 5×) bivalent IgG neutralisation loss thresholds across 2000–2026.

**Figure S3:**
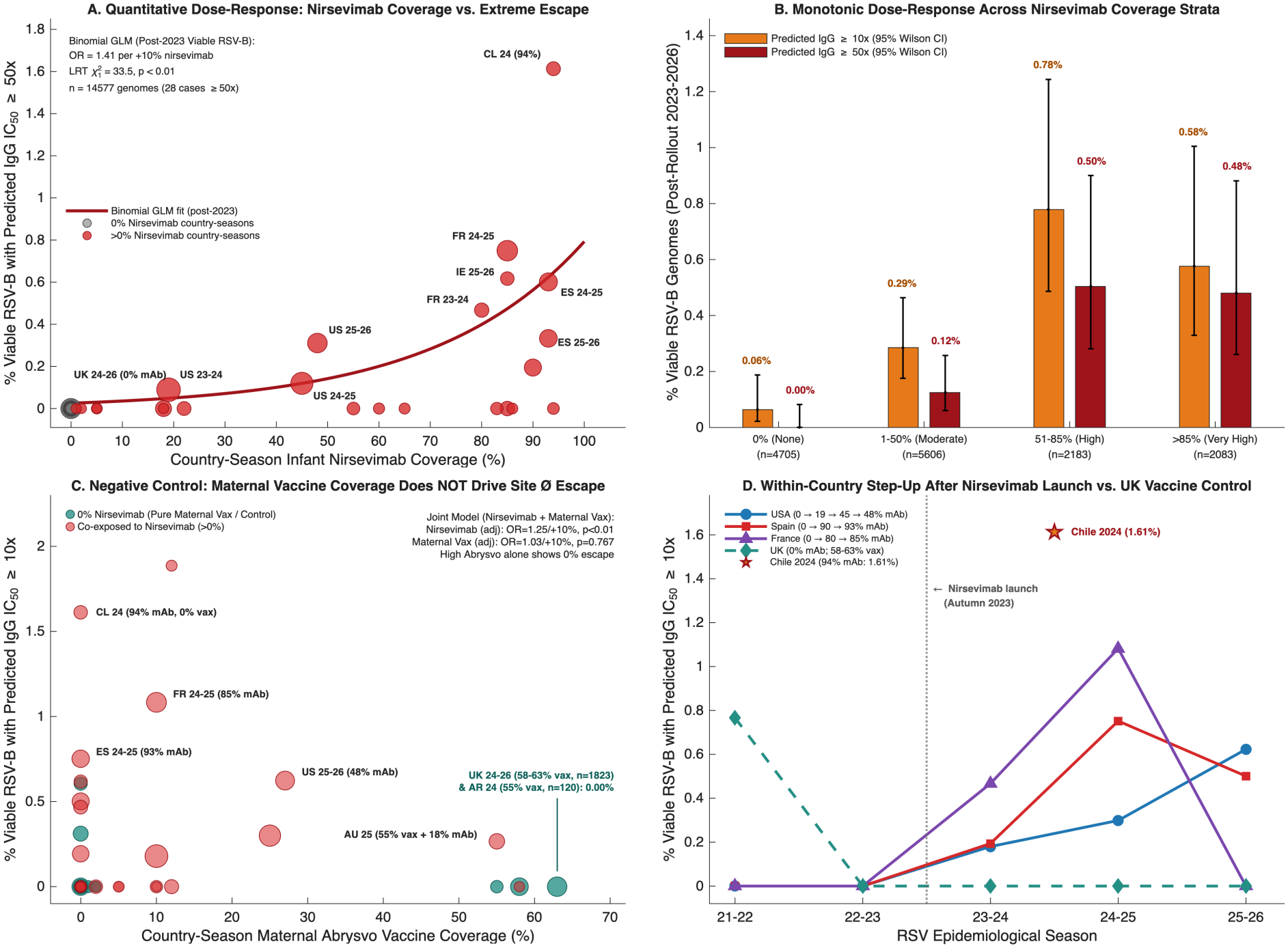
Country–season infant nirsevimab coverage dose–response, maternal Abrysvo negative control, and longitudinal post-launch trajectories in RSV-B. (A) Binomial logistic regression of post-2023 viable RSV-B extreme escape (≥ 50× predicted IgG fold-change; *n* = 14,577, 28 events) against country–season infant nirsevimab coverage (OR 1.41 per +10% coverage, asymptotic genome-level LRT 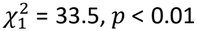). (B) Predicted escape across four infant nirsevimab coverage strata (0%, 1–50%, 51–85%, and >85%) for ≥ 10× and ≥ 50× predicted IgG escape with 95% Wilson confidence intervals. (C) Negative-control comparison against maternal Abrysvo coverage showing no detected ≥ 10× Site Ø escape in high-Abrysvo, 0%-nirsevimab settings (UK 2024–2026, *n* = 1,823; Argentina 2024, *n* = 120) and null adjusted maternal vaccine effect (adjusted OR 1.03 per +10%, *p* = 0.767) versus persistent nirsevimab association (adjusted OR 1.25 per +10%, *p* < 0.01). (D) Within-country seasonal step-up in RSV-B ≥ 10× escape following autumn 2023 nirsevimab introduction across the USA, Spain, France, and Chile compared with the UK vaccine-only comparator.

**Figure S4:**
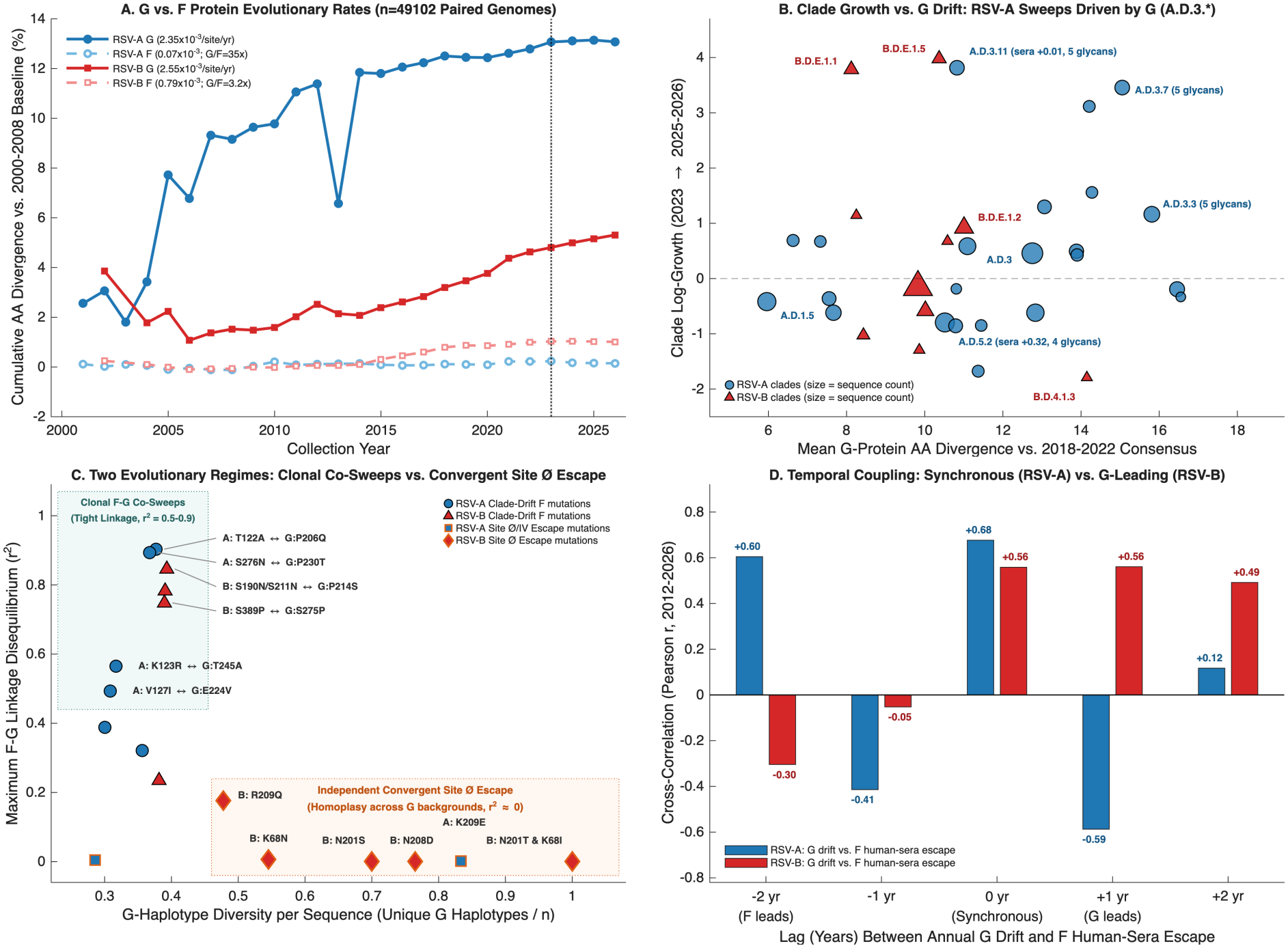
Paired F–G evolutionary rates, clade growth versus G divergence, clonal F–G linkage disequilibrium versus convergent Site Ø escape, and temporal F–G coupling. (A) Cumulative G- and F-protein amino acid divergence relative to the 2000–2008 baseline across 49,102 paired genomes (G/F evolutionary rate ratio 35× in RSV-A versus 3.2× in RSV-B). (B) Post-2023 clade log-growth (2023 → 2025–2026) versus mean G-protein amino acid divergence relative to the 2018–2022 consensus, illustrating RSV-A A.D.3.* expansion driven by G divergence and glycosylation alongside RSV-B B.D.E.1.* clades. (C) Maximum F–G linkage disequilibrium 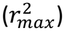 versus G-haplotype diversity per sequence separating clonal F–G co-sweeps ( *r*^2^ = 0.5–0.9) from Site Ø escape substitutions exhibiting low linkage with common G markers (R209Q, K68N, N201S, N208D, N201T, and K68I; *r*^2^ ≈ 0). (D) Lagged cross-correlation (2012–2026, lags −2 to +2 years) between annual G divergence and F polyclonal human-sera escape showing synchronous dynamics in RSV-A (*r* = +0.68 at lag 0) and G-leading coupling in RSV-B (*r* = +0.56 at lags 0 and +1 year).

**Figure S5:**
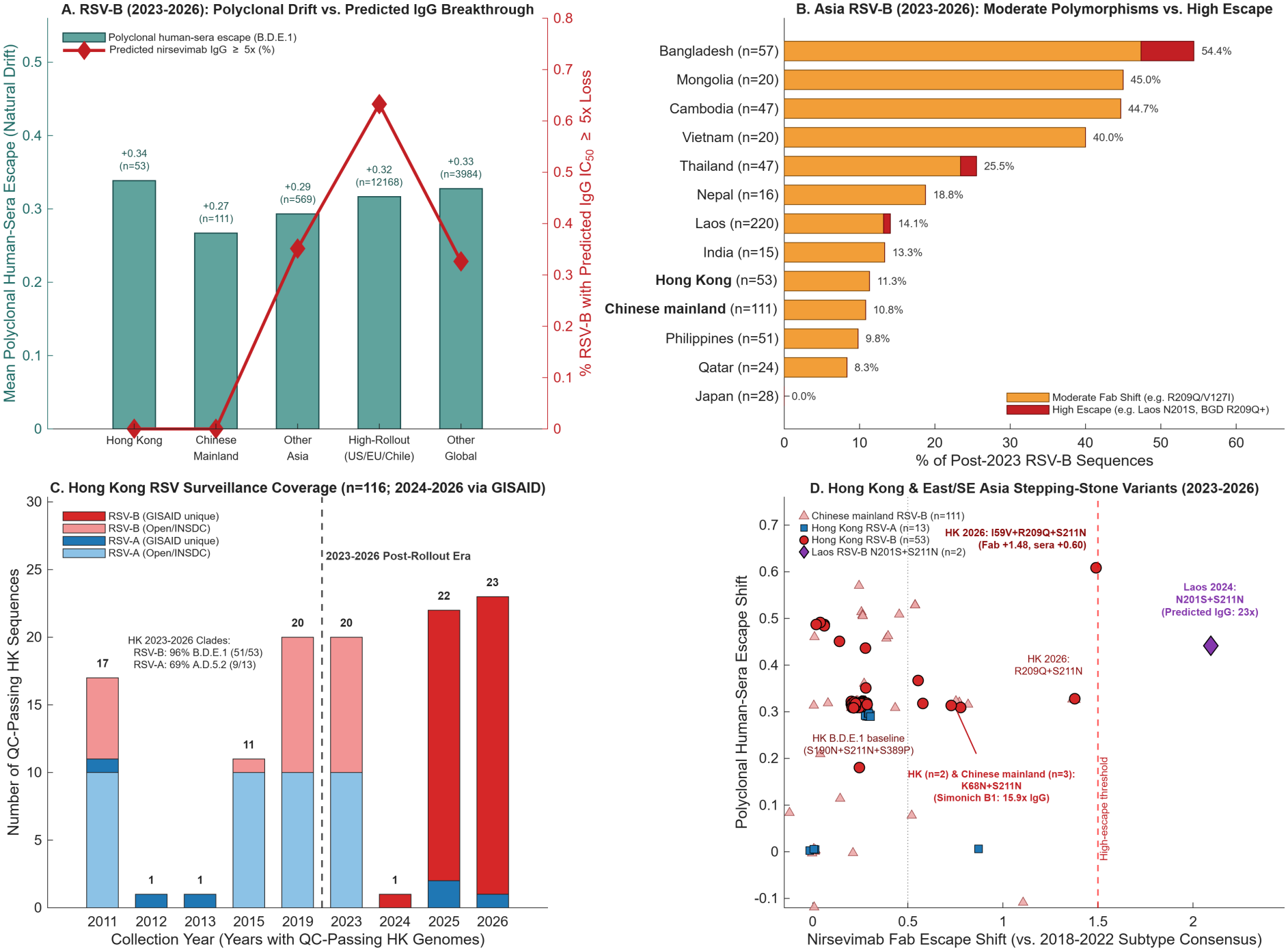
Asia, Chinese mainland, and Hong Kong SAR post-2023 RSV-B surveillance, moderate Fab polymorphisms, and stepping-stone variants. (A) Post-2023 RSV-B mean polyclonal human-sera escape versus predicted nirsevimab IgG ≥ 5× escape across Hong Kong (*n* = 53), Chinese mainland (*n* = 111), other Asia (*n* = 569), high-rollout countries (US/EU/Chile, *n* = 12,168), and other global settings (*n* = 3,984). (B) Country-level Asian RSV-B (2023–2026) breakdown distinguishing moderate Fab-shift polymorphisms (e.g., R209Q/V127I) from high-escape variants (e.g., Laos N201S). (C) Longitudinal Hong Kong RSV genomic surveillance coverage (*n* = 116 quality-controlled genomes across 2011–2026; 2024–2026 sourced primarily via GISAID, with post-2023 clades 96% B.D.E.1 in RSV-B and 69% A.D.5.2 in RSV-A). (D) Hong Kong and East/Southeast Asian stepping-stone variants (2023–2026) plotted by nirsevimab Fab escape shift versus polyclonal human-sera escape shift, highlighting Hong Kong I59V + R209Q + S211N, R209Q + S211N, and K68N + S211N alongside Laos N201S + S211N.

**Figure S6:**
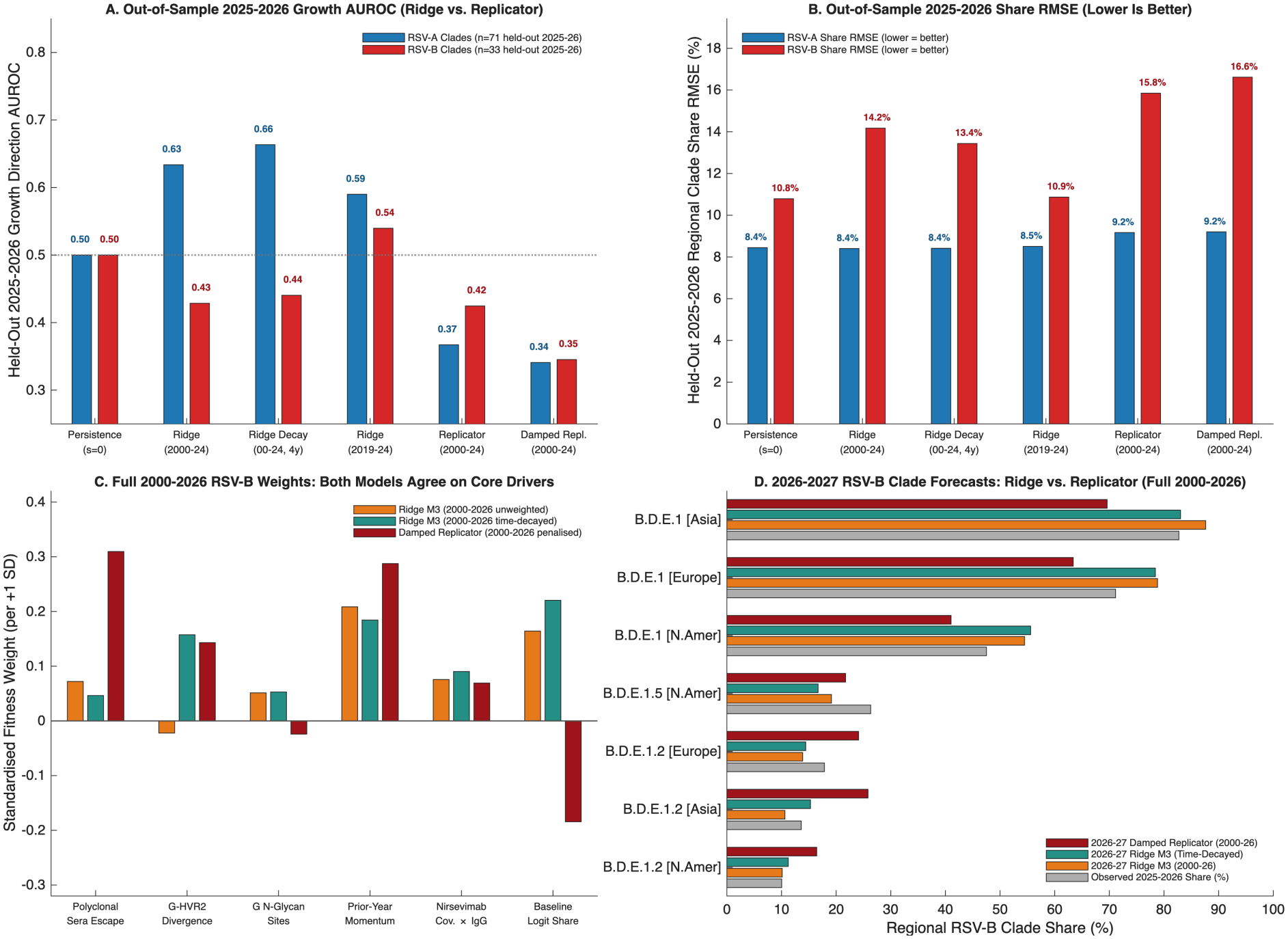
Out-of-sample 2025–2026 Module 1 regional clade-turnover comparison (Ridge regression versus multinomial replicator), 26-year RSV-B standardised weights, and exploratory 2026–2027 regional projections. (A, B) Held-out 2025–2026 regional clade growth-direction AUROC (A) and regional clade-share RMSE in percentage points (B) comparing persistence, Ridge regression windows (2000–2024 unweighted, 4-year exponential decay, and 2019–2024), and multinomial replicator models across RSV-A (n = 71 clade–region observations) and RSV-B (n = 33); because this window also guided specification comparison, prospective evaluation on subsequent seasons is required. (C) Full 2000–2026 RSV-B standardised fitness weights comparing unweighted Ridge, time-decayed Ridge, and the frequency-damped multinomial replicator (descriptive penalised weights without parametric significance labels). (D) Exploratory 2026–2027 regional RSV-B clade-share projections comparing Ridge and frequency-damped replicator models against observed 2025–2026 shares across Asia, Europe, and North America.

